# Vision-language decision models for critical view of safety assessment in laparoscopic cholecystectomy: a multicenter benchmark study

**DOI:** 10.64898/2026.12.22.26371271

**Authors:** Ali Homaei, Ava Sajjadi, Amir Rouhollahi, Ali Tavakkoli, Farhad R. Nezami

**Author notes:** Corresponding author: Farhad R. Nezami.

## Abstract

**Background:** Accurate assessment of the Critical View of Safety (CVS) is essential during laparoscopic cholecystectomy. Vision-language models offer a flexible approach to assessing surgical images, but their accuracy and computational efficiency relative to specialized models remain unclear. We compared zero-shot and adapted vision-language models with vision-only encoders and CVS-specific classifiers.

**Methods:** We evaluated 300 surgical clips (5,400 frames) from the multicenter SAGES CVS Challenge 2024 test set. Five vision-language models were evaluated without training (zero-shot), and three were also evaluated after adaptation. We compared them with trained vision encoders and released CVS classifiers. We measured mean average precision (mAP), complete-CVS detection performance, external validation results, and inference cost. Because the test set was used repeatedly, comparisons on SAGES are exploratory.

**Results:** Zero-shot vision-language models achieved an mAP of 0.147–0.259 (chance, 0.150). After adaptation, Clef-Flash 9B achieved an mAP of 0.638 (95% CI, 0.583–0.687), compared with 0.594 for EVA-02-L and 0.665 for the specialized EdgeCVS-5M classifier. Complete CVS was present in 3.4% of frames. At a conservative validation-selected threshold, Clef-Flash achieved a sensitivity of 0.391 and a positive predictive value of 0.426 for complete-CVS detection. On the external Endoscapes dataset, the designated comparison between d1-3B and EVA-02-L showed no clear difference in mAP (difference, 0.0004; 95% CI, −0.057 to 0.051). Clef-Flash required approximately 159–176 ms per frame and 18 GiB of GPU memory, compared with 3.3 ms and 0.07 GiB for EdgeCVS-5M.

**Conclusions:** Adaptation improved vision-language model performance. However, the best released task-specific classifier achieved higher observed mAP at a substantially lower computational cost. No model was shown to be safe for autonomous decisions during surgery. Independent prospective evaluation is still needed.

## 1 Introduction

The Critical View of Safety (CVS) is a key safety step in laparoscopic cholecystectomy. Before dividing the cystic duct and artery, surgeons must confirm three conditions: only two structures enter the gallbladder, the hepatocystic triangle is cleared, and the lower third of the gallbladder is separated from the liver to expose the cystic plate [1, 2].

Automated assessment of these criteria could support surgical quality review and potentially provide intraoperative feedback. Multicenter video benchmarks now allow systematic evaluation of CVS recognition models [2]. Existing approaches include staged multitask models [3], anatomical graph-based methods [4–6], specialized surgical vision encoders [7, 8], and efficient classifiers such as EdgeCVS [9].

Vision-language models can assess different surgical tasks through natural-language questions without requiring separate classifiers. However, this flexibility does not necessarily improve classification accuracy [10]. Recent studies have explored criterion-based questioning and model adaptation in surgical applications [11-13]. System One vision-language decision models answer image-based yes/no questions in a single forward pass. Whether these models can improve CVS assessment compared with specialized classifiers remains unclear. Their reliability in identifying complete CVS and their computational requirements are also important considerations for intraoperative use.

We evaluated five System One vision-language decision models without adaptation and three after adaptation using SAGES data. We compared their performance with vision-only encoders trained on the same data partition and released CVS-specific classifiers. We assessed criterion-level accuracy, complete-CVS detection, external performance, inference speed, and GPU memory use to determine whether the flexibility of vision-language models offers a practical advantage over specialized approaches.

## 2 Methods

### Data and reference standard

This retrospective diagnostic-accuracy benchmark followed CLAIM reporting principles [14]. The SAGES CVS Challenge 2024 dataset included 1,000 surgical clips from 54 institutions across 24 countries. Each clip was 90 seconds long and contained 18 annotated frames. Three independent raters assessed each CVS criterion [2]. Perceptual-hash screening identified 67 groups of overlapping footage. We excluded 29 training clips that duplicated test footage. The final dataset included 537 training clips, 134 validation clips, and the unchanged official test set of 300 clips (5,400 frames; Supplementary Table S1). Validation was fold 0 of a case-grouped, stratified five-fold split. The reference standard for each criterion was the majority vote of three raters. Confidence-weighted labels were used in secondary analyses. Models returned probabilities for each of the three CVS criteria, from which complete-CVS assessments were derived. Figure 1 summarizes the study design.

**Figure 1.**
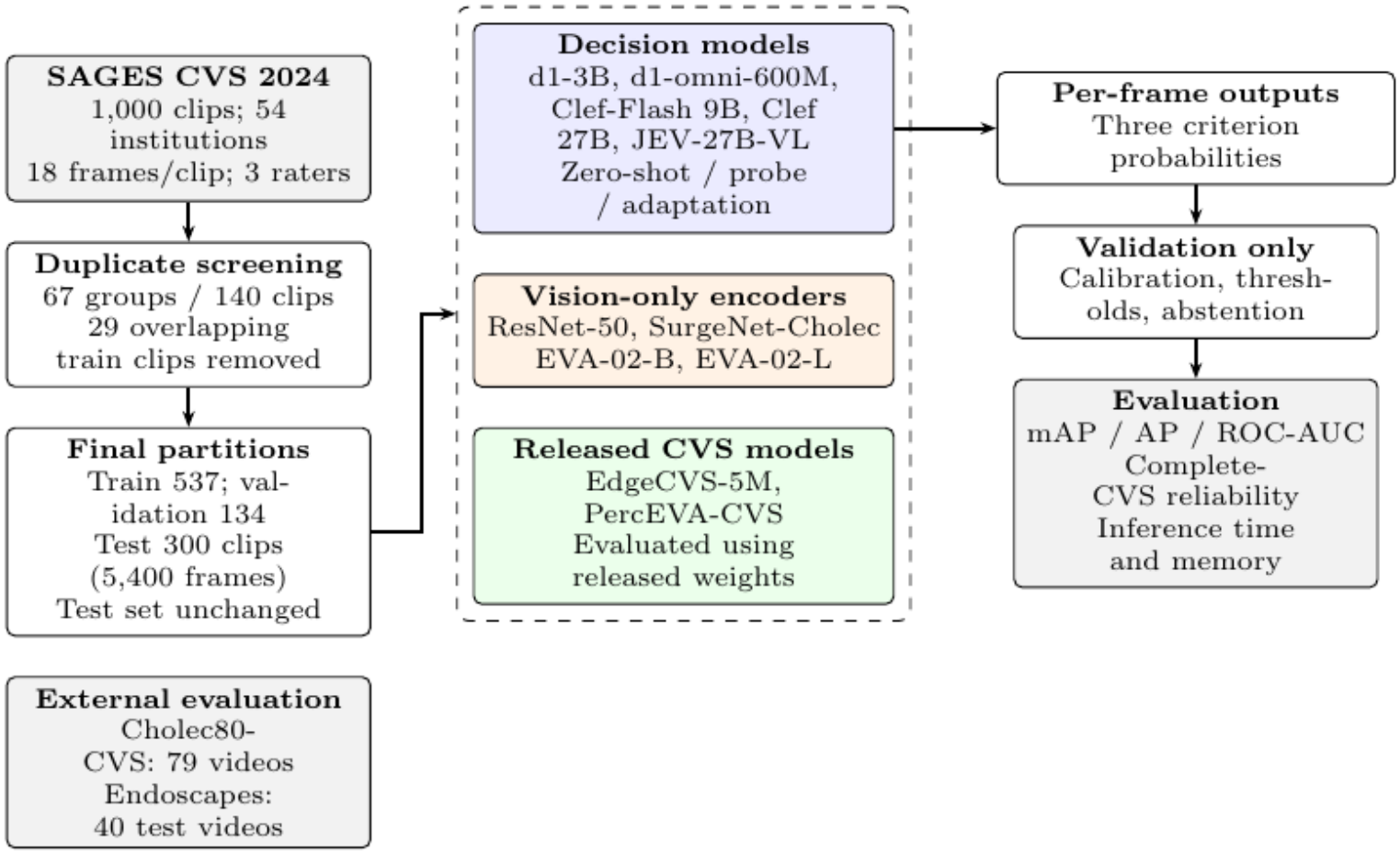
Study design. Duplicate footage was screened before training. The official test set remained unchanged. Calibration and thresholds used validation data only. External datasets were evaluated separately. Source: Authors’ illustration.

### Intended use and ranking

The intended application was real-time confirmation of all three CVS criteria before division of the cystic duct and artery. We ranked models by accuracy, followed by inference speed and GPU memory use. Accuracy was assessed using test mean average precision (mAP), complete-CVS discrimination, predictive value at a conservative operating point, and external performance. The clinical lead established this ranking after reviewing the SAGES results. Therefore, the ranking was descriptive rather than prespecified. Processing every frame of a 25–30 frames-per-second video requires an inference time of no more than 33– 40 ms per frame, whereas one assessment per second allows up to 1,000 ms.

### Models and comparators

Five System One vision-language models were evaluated zero-shot: Liquid d1-3B, d1-omni-600M, Clef-Flash 9B, Clef 27B, and JEV-27B-VL. Three were also adapted using SAGES data. Each model answered fixed yes/no questions corresponding to the three CVS criteria. We extracted criterion probabilities from the models’ native answer-token, decision-head, or schema-head scores (Supplementary Table S2).

The vision-only comparators included ResNet-50, SurgeNet-Cholec, EVA-02-B, and EVA-02-L. Each encoder was equipped with a three-output classification head. We also evaluated two released CVS-specific models, EdgeCVS-5M and PercEVA-CVS, using the authors’ pretrained weights [9, 15].

PercEVA used 500 training clips and 200 selection clips, which together included all 134 clips in our validation set. Its documented split also contained 29 official training clips that overlapped with test footage, although exposure of the released checkpoint to these clips could not be verified. The exact training split for EdgeCVS-5M was unavailable. These differences limit direct comparisons of validation-selected thresholds. Additional details on model architectures and prediction methods are provided in the Supplementary Methods and Supplementary Table S4.

### Training regimes

We applied rank-16 low-rank adaptation (LoRA) to the language model alone or to both the language model and vision encoder to assess the contribution of visual adaptation. The d1-omni-600M model and conventional vision-only encoders were fully fine-tuned.

Training used binary cross-entropy loss against majority-vote labels. Checkpoints were selected based on validation mAP. Adaptation methods differed across model families, as detailed in Supplementary Table S3.

A data-loader defect caused the augmentation applied during the first epoch to be repeated in subsequent epochs until it was corrected on 13 October 2026. Earlier runs were retained as sensitivity analyses. Both original language-model-only LoRA runs preceded this correction. Following review, we trained Clef-Flash with two additional seeds and repeated language-only adaptation using corrected augmentation for a matched comparison. Other settings remained unchanged. These runs did not guide model selection. EVA-02-L already had three training seeds.

### Implementation and statistics

We used fixed model revisions throughout the experiments. Evaluation metrics for released models were reproduced within a tolerance of 10^−12^ (Supplementary Table S4). Differentiable implementations of the three adapted System One architectures were checked against available source tests, although exact maximum deviations could not be recovered from the comparison logs.

Experiments used one NVIDIA RTX 5090 GPU (Supplementary Methods). Inference cost was measured in an initial session and three postreview sessions on an otherwise idle GPU. Clef-Flash was also timed with and without an optimized causal-convolution kernel.

The primary reported outcome was test mAP across the three CVS criteria, using majority-vote labels as the reference standard. This matched SAGES sub-challenge A, although its prospective designation was not documented. Secondary outcomes included criterion-level average precision, ROC-AUC, calibration, complete-CVS discrimination and predictive values, selective prediction, external performance, inference latency, and GPU memory use. Calibration parameters, complete-CVS thresholds, and abstention bands were determined using validation data only [16, 17, 18].

Complete CVS required all three majority-vote criteria. The original analysis predicted complete CVS when all criterion probabilities exceeded their individual validation max-F1 thresholds, which were not optimized for complete-CVS detection.

We also evaluated complete CVS using a composite score calculated as the product of the three criterion probabilities. Models trained in this study used validation-calibrated probabilities, whereas released models were not calibrated post hoc. Average precision was used to assess discrimination of the composite score.

Two composite-score thresholds were selected using validation data. The first maximized complete-CVS F1, while the second was the lowest threshold achieving at least 0.99 specificity on validation. We prioritized specificity because falsely confirming CVS may pose greater intraoperative risk. At each threshold, we reported prevalence, true positives, false positives, false negatives, sensitivity, specificity, positive predictive value (PPV), and negative predictive value (NPV). We also examined positive prediction rates according to the number of raters identifying complete CVS. Temporal decision stability was assessed by calculating prediction changes per minute between consecutive annotated frames.

Confidence intervals were calculated using 1,000 case-group bootstrap resamples, and paired differences were assessed using 2,000 matched resamples. The 300 test clips formed 293 footage-based groups, which may not represent distinct patients. Confidence intervals did not account for variation across random seeds or multiple comparisons and may not fully capture dependence at the patient, surgeon, or institutional level. Confidence intervals containing zero were not interpreted as evidence of equivalence.

All SAGES comparisons and confidence intervals were considered exploratory because the test set was used repeatedly. We saved 61 full evaluations, including three runs added after review, and three partial evaluations. Some later configurations, including Clef-Flash vision-encoder LoRA, were planned after earlier test results became available. Although checkpoint and variant selection relied on validation mAP, previous test results may have influenced subsequent experimental choices.

The Clef-Flash versus EVA-02-L comparison was not prespecified. We stored 247 paired comparisons without adjustment for multiple testing. Supplementary Table S21 documents the evaluation sequence and the best test result known at each stage. The Endoscapes evaluation plan was recorded on 13 October 2026, after some predictions had already been generated, so prior inspection cannot be excluded. The designated comparison was between d1-3B with language-and-vision LoRA and EVA-02-L. Subsequent comparisons were considered exploratory.

## 3 Results

### Model performance and adaptation

Duplicate screening removed 29 training clips overlapping the unchanged 300-clip test set. Zero-shot decision models achieved mAP 0.147–0.259, compared with chance at 0.150. Fine-tuned vision-only encoders achieved 0.361–0.594 (Table 1).

**Table 1.**
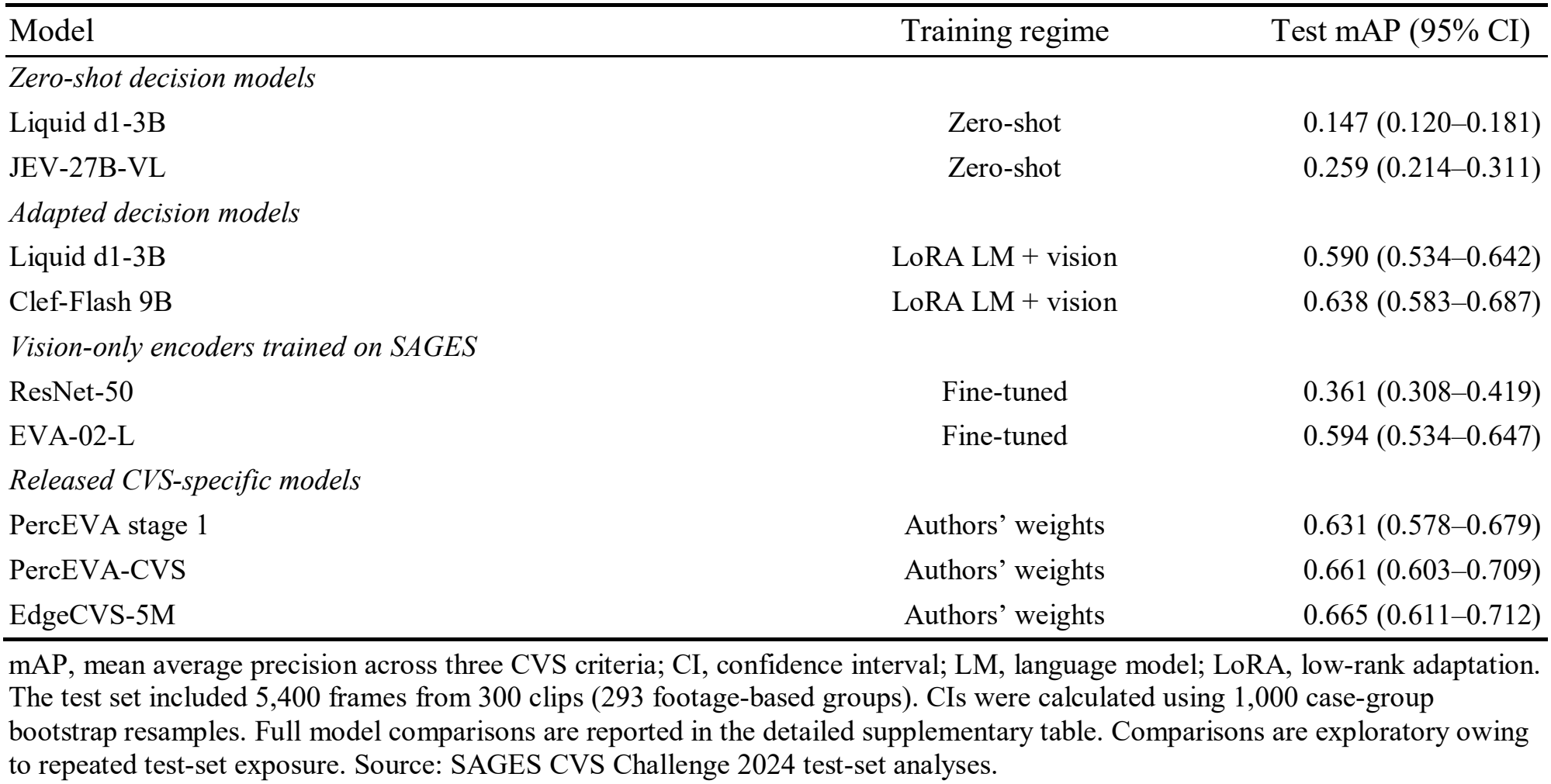
Selected model performance on the SAGES CVS 2024 test set.

Among the adapted decision models, Clef-Flash 9B with language-and-vision LoRA achieved 0.638 (95% CI, 0.583–0.687). EVA-02-L achieved 0.594 (paired difference, +0.044; 95% CI, 0.015–0.076). Released PercEVA stage 1 achieved 0.631 (difference, +0.007; 95% CI, −0.030 to +0.037). For this seed, differences from EdgeCVS-5M (−0.027; −0.058 to +0.006) and PercEVA-CVS (−0.023; −0.059 to +0.010) included zero. Liquid d1-3B achieved 0.590 (0.534–0.642). Its difference from EVA-02-L was −0.004 (−0.033 to +0.028). Released models used different training procedures and development splits.

Across three seeds, Clef-Flash achieved mean mAP 0.633 (SD, 0.005; range, 0.629–0.638). EVA-02-L achieved 0.592 (range, 0.589–0.594; Supplementary Table S16). Seed-matched differences were +0.044 (0.015–0.076), +0.035 (0.006–0.063), and +0.042 (0.007–0.073). All nine seed pairings favored Clef-Flash by +0.035 to +0.049, with intervals excluding zero. The two additional Clef-Flash seeds scored below EdgeCVS-5M by −0.036 (−0.069 to −0.003) and −0.034 (−0.068 to −0.001). Differences from PercEVA-CVS were −0.032 (−0.067 to +0.002) and −0.030 (−0.063 to +0.001).

Vision-and-language adaptation improved mAP over language-only adaptation. Two d1-3B runs using the earlier repeated-augmentation procedure achieved 0.466 and 0.584 (difference, +0.118; 95% CI, +0.089 to +0.144).

For Clef-Flash, the augmentation-matched language-only run achieved 0.560 (0.501–0.616). This was 0.078 lower than the vision-adapted run (0.053–0.103), and 0.069 and 0.071 lower than its two additional seeds. It was also below EVA-02-L by 0.034 (−0.066 to −0.0004). The advantage over EVA-02-L appeared only with vision adaptation. That adaptation also improved external mAP on Endoscapes (+0.066; 0.028– 0.111) and Cholec80-CVS (+0.047; 0.012–0.083).

A linear head on the adapted d1-3B vision tower achieved 0.542. The full adapted model achieved 0.048 more (0.019–0.074). However, this control removes the entire language-model stack, including its pretraining, size, and attention-based readout. This gain supports the full architecture, but does not isolate language reasoning (Supplementary Table S17).

### Complete-CVS detection

We next assessed complete-CVS confirmation. Complete CVS was present in 184 of 5,400 test frames (3.4%), in 40 of 300 clips. Complete-CVS discrimination showed no consistent advantage for adapted decision models (Figure 2). Composite-score average precision was 0.376 for Clef-Flash, 0.322 for d1-3B, 0.308 for EVA-02-L and 0.320–0.345 for the released models; every paired difference of Clef-Flash from an encoder or released model included zero except that from EVA-02-B (Supplementary Table S19). Higher criterion-level mAP did not establish better complete-CVS detection.

**Figure 2.**
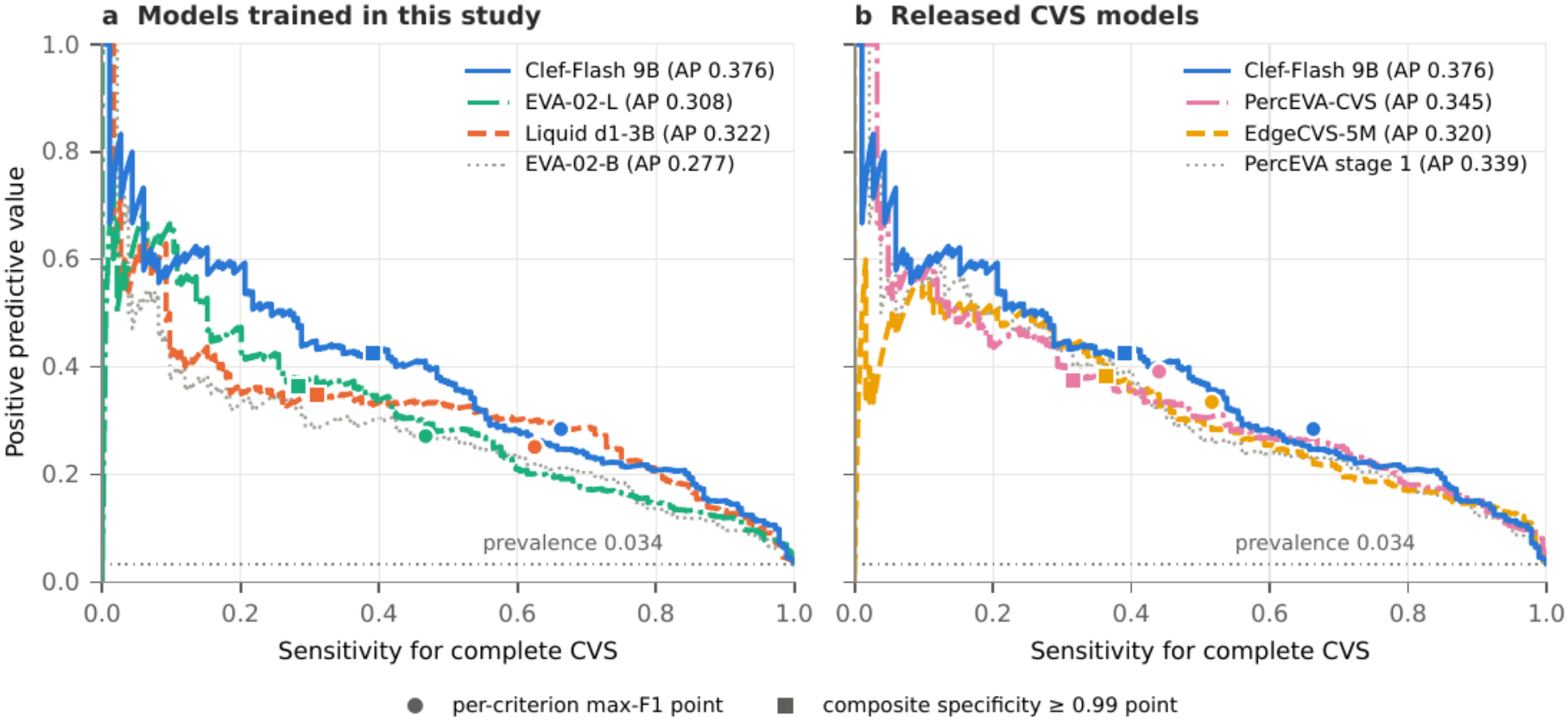
Complete-CVS precision–recall curves for Clef-Flash 9B versus (a) models trained here and (b) released CVS models across 5,400 test frames. Composite scores multiply the three criterion probabilities. The dotted line indicates prevalence (0.034). Circles indicate criterion-level max-F1 thresholds; squares indicate composite thresholds targeting validation specificity ≥0.99. Only models trained here were validation calibrated. Source: SAGES CVS Challenge 2024 test-set analyses.

At the original per-criterion max-F1 operating point, Clef-Flash called 429 frames complete CVS. Of these, 122 were correct (sensitivity, 0.663; specificity, 0.941; PPV, 0.284; Supplementary Table S18). Released models made fewer positive calls, with PPV 0.335–0.399 and sensitivity 0.397–0.516. Threshold placement largely explained these differences.

At the conservative composite operating point, test specificity was 0.978–0.984 across models. Clef-Flash detected 72 of 184 complete-CVS frames (sensitivity, 0.391; PPV, 0.426). EVA-02-L detected 52 (sensitivity, 0.283; PPV, 0.364). Released models detected 58–67 (sensitivity, 0.315–0.364; PPV, 0.374– 0.406). All PPV intervals overlapped (Supplementary Table S18). Despite high specificity, approximately 57% or more of positive calls were incorrect across evaluated operating points. Low complete-CVS prevalence contributed to modest PPV (Table 2).

**Table 2.** Complete-CVS performance at the conservative validation-selected operating point.

| Model | TP | FP | Sensitivity | PPV |
|---|---|---|---|---|
| *Adapted decision models* |  |  |  |  |
| Clef-Flash 9B | 72 | 97 | 0.391 | 0.426 |
| Liquid d1-3B | 57 | 107 | 0.310 | 0.348 |
| *Vision-transformer encoders* |  |  |  |  |
| EVA-02-L | 52 | 91 | 0.283 | 0.364 |
| EVA-02-B | 53 | 114 | 0.288 | 0.317 |
| *Released CVS-specific models* |  |  |  |  |
| EdgeCVS-5M | 67 | 108 | 0.364 | 0.383 |
| PercEVA stage 1 | 58 | 85 | 0.315 | 0.406 |
| PercEVA-CVS | 58 | 97 | 0.315 | 0.374 |

Complete CVS was present in 184/5,400 test frames (3.4%). TP, true positives; FP, false positives; PPV, positive predictive value. Thresholds targeted validation specificity ≥0.99; test specificity ranged from 0.978 to 0.984. Only models trained here were validation calibrated. Development-data overlap limits threshold comparability. Additional operating-point metrics and 95% bootstrap intervals are reported in the detailed supplementary table. Source: SAGES CVS Challenge 2024 test-set analyses.

Model calls varied with rater agreement. At the per-criterion operating point, Clef-Flash identified 78.8% of 52 unanimously positive frames. It identified 61.4% of frames with two positive raters, 41.5% with one, and 3.3% with none. Released models identified 48.1–63.5% of unanimous frames (Supplementary Table S20). A second three-rater panel achieved 0.698 mAP against the first (Supplementary Table S8). Figure 3 shows selected examples. Calibration and abstention analyses appear in Supplementary Table S10.

**Figure 3.**
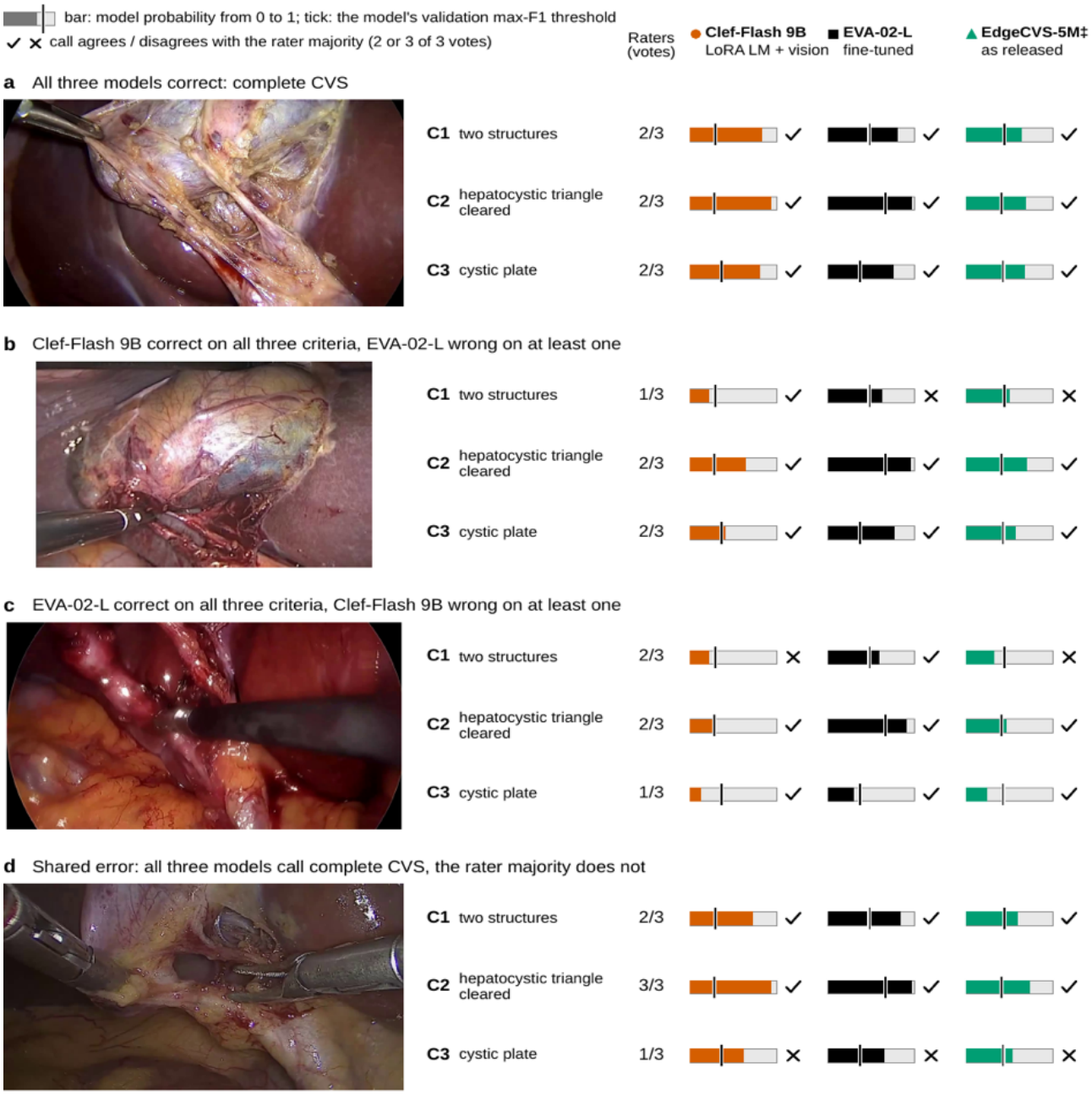
Surgical examples and model predictions. Four rule-selected categories illustrate agreement and disagreement with three-rater majority labels. Bars indicate criterion probabilities; ticks indicate validation-selected thresholds. Examples are not representative of overall performance. Source: SAGES CVS Challenge 2024 (Alapatt et al.), CC BY-NC 4.0; annotations and layout by this study.

### Inference cost and temporal stability

In the principal benchmark, Clef-Flash required 159.4 ms per frame and 18.01 GiB of GPU memory, processing about 6 frames per second. EVA-02-L required 11.2 ms and 1.78 GiB, or about 89 frames per second (Supplementary Table S11). EdgeCVS-5M required 3.3 ms and 0.07 GiB, or about 300 frames per second. d1-3B required 65.2 ms and 5.95 GiB, or about 15 frames per second (Supplementary Table S11).

In three later sessions on an otherwise idle GPU, median times were 176 ms (range, 176–177) for Clef-Flash and 12.3 ms (11.9–12.3) for EVA-02-L. EdgeCVS-5M required 3.3 ms (3.3–3.6), and d1-3B required 72 ms. Clef-Flash was about 14 times slower than EVA-02-L in both benchmarks. PercEVA-CVS required 14.3 ms (14.2–14.3) and 1.88 GiB in streaming mode. Each call processed one new frame using a cached 15-second window.

Timings depend on implementation. Clef-Flash used reference PyTorch convolutions for its linear-attention layers. A prebuilt optimized kernel reduced its time to 174 ms (173–174), only 1.5% faster. The kernel did not explain the latency. EdgeCVS-5M, EVA-02-L, and PercEVA-CVS could process every frame at 30 frames per second. Clef-Flash could process about one in five frames, and d1-3B about one in two. All models could sustain one assessment per second.

PercEVA-CVS had the fewest decision changes (1.0 flips per minute, averaged across criteria). It was followed by PercEVA stage 1 (1.2), EdgeCVS-5M (1.3), EVA-02-L (1.5), Clef-Flash (1.7), and d1-3B (1.8).

### External validation

For models trained in this study, Cholec80-CVS [22, 23] and the Endoscapes test split were independent of task-specific CVS training. Potential pretraining overlap was not excluded. Released models provided contextual comparisons only. EdgeCVS-5M was reportedly trained on Endoscapes, and neither released model had a complete list of development videos.

Positive criterion prevalence was 0.6–3.2% on Cholec80-CVS, 17–28% on Endoscapes, and 10–24% on SAGES. We compared mAP only within datasets because it depends on prevalence. The detailed supplementary table also reports ROC-AUC, which is prevalence-independent.

On the 40-video Endoscapes test set, the designated d1-3B versus EVA-02-L comparison yielded +0.0004 mAP (−0.057 to +0.051). In exploratory comparisons, Clef-Flash exceeded EVA-02-L by 0.076 (0.026– 0.114) on Endoscapes and 0.030 (−0.014 to +0.068) on Cholec80-CVS (Supplementary Table S12). Across three seed-matched pairs, Endoscapes differences were +0.076, +0.067, and +0.040 (0.000 to +0.095). Cholec80-CVS differences were +0.030, +0.059, and +0.010 (−0.023 to +0.049).

Clef-Flash and PercEVA-CVS achieved similar Endoscapes mAP (0.634 and 0.633). On Cholec80-CVS, Clef-Flash scored 0.189, below PercEVA-CVS (0.217) and EdgeCVS-5M (0.255). Its difference from EdgeCVS-5M was −0.066 (−0.135 to −0.004). Temporal context improved mAP by at most 0.010 over the matched single-frame control. Auxiliary anatomy-box losses showed no demonstrated improvement (−0.010 for EVA-02-B; +0.006 for EVA-02-L; Supplementary Table S17).

## 4 Discussion

Adaptation improved CVS performance, but vision-language models did not demonstrate an overall advantage over specialized classifiers. Clef-Flash 9B achieved a mAP of 0.638 (three-seed mean, 0.633), exceeding the in-house vision transformers across seeds but remaining numerically below the released EdgeCVS-5M [9] and PercEVA-CVS classifiers. These exploratory comparisons should be interpreted cautiously because some paired confidence intervals included zero and the released models used different development data. EdgeCVS-5M also required substantially less computation. Higher criterion-level accuracy did not demonstrably improve complete-CVS discrimination or predictive value.

All five zero-shot models performed poorly (mAP 0.147–0.259; chance, 0.150). A general question-answering interface did not replace CVS-specific training. Adapting the vision encoder improved Clef-Flash mAP by 0.069–0.078 over language-only adaptation and improved external performance. The d1-3B vision-tower control favored the full adapted architecture. However, it could not separate language reasoning from differences in model size or readout. Higher criterion mAP did not ensure reliable complete-CVS confirmation. At the conservative threshold, only 42.6% of Clef-Flash’s positive calls matched majority-vote labels. Clef-Flash needed approximately 18 GiB and 159–176 ms per frame, versus 0.07 GiB and 3.3 ms for EdgeCVS-5M. It could not process every frame at 30 frames per second.

These findings are consistent with reports on general vision-language classification [10] and task-specific surgical reasoning [4, 6, 11-13, 19]. Published SAGES leaderboard entries often used larger training sets and did not report confidence intervals. These rankings are not directly comparable (Supplementary Table S13). Raters agreed unanimously on 73–82% of frames per criterion, and a second panel reached 0.698 mAP against the first. Label disagreement complicates model comparison [20].

Our descriptive, accuracy-first ranking favored released specialized classifiers over adapted decision models. EdgeCVS-5M (mAP 0.665) and PercEVA-CVS (0.661) led, including on the 274 test clips without duplicated footage (0.663 and 0.654). Clef-Flash followed (three-seed mean 0.633), without demonstrated superiority for complete CVS or independent external generalization. EdgeCVS-5M was faster than PercEVA-CVS (3.3 versus 14.3 ms per frame), while PercEVA-CVS had more stable temporal calls. The ranking does not establish clinical readiness. The released models’ development partitions were incompletely documented. An untouched multicenter dataset is needed for a fair comparison.

The SAGES test split underwent 61 full and three partial evaluations, with 247 stored paired comparisons and no multiplicity correction (Supplementary Table S21). Although checkpoints were selected using validation mAP, earlier test results informed later configurations. The Clef-Flash advantage over EVA-02-L remains exploratory. Two later seeds reproduced the advantage (+0.035 to +0.049 across nine pairings), but do not remove test-informed design. The Endoscapes comparison designated in advance involved d1-3B, not Clef-Flash, and was committed after some predictions existed. Excluding 26 test clips overlapping original training footage left a Clef-Flash–EVA-02-L difference of +0.048 (+0.018 to +0.078). Released models used different development partitions, and adaptation differed across families. Case-group confidence intervals do not guarantee independence at the patient, surgeon, or institution level [21]. Although we assessed temporal stability between annotated frames, this approach may not capture short-term prediction changes or errors during continuous intraoperative video analysis. Finally, this retrospective frame-level study lacked a prespecified clinical reliability target. Model predictions must not authorize anatomical division.

## 5 Conclusions

Adaptation improved CVS assessment. Clef-Flash achieved higher criterion-level mAP than in-house vision transformers but remained below the best released classifier. No overall advantage in complete-CVS reliability or external generalization was demonstrated. Computational cost and limited reliability restrict autonomous intraoperative use.

EdgeCVS-5M ranked highest under our retrospective accuracy-and-cost criteria, but this does not establish clinical readiness. Independent prospective validation with predefined reliability targets is necessary before clinical use.

## Data Availability

The source datasets are openly available from their providers: SAGES CVS Challenge 2024 (https://huggingface.co/datasets/CAMMA-public/SAGES_CVS_Challenge_2024), Cholec80 (https://camma.unistra.fr/datasets/), Cholec80-CVS (https://doi.org/10.1038/s41597-023-02073-7) and Endoscapes2023 (https://github.com/CAMMA-public/Endoscapes). Other data produced in the present study are available upon reasonable request to the authors.

