## Supplementary Material for "Vision-language decision models for critical view of safety assessment in laparoscopic cholecystectomy: a multicenter benchmark study"

### Supplementary Methods

#### Questions posed to the decision models

Every System One decision model received the same state and the same three questions, one per criterion. The state named the image as a single frame from a laparoscopic cholecystectomy video during dissection of the hepatocystic triangle, and instructed the model to judge only what was visible in that frame. Each question restated its criterion and asked what was visible, not whether it was safe to proceed, and each carried a description of what counted as true and as false. The state sentence, the three questions and those descriptions are printed verbatim in Supplementary Table S2.

#### Training settings

Learning rates, batch sizes and accumulation, epoch caps and patience, and the number of trained parameters are given per regime in Supplementary Table S3. For the conventional encoders the regimes were a frozen backbone with a head, a fine-tuned encoder, the anatomy-assisted variants and the causal temporal head on cached embeddings. For the decision models they were a frozen probe on the answer slot of Liquid d1-3B and LoRA on the language model of that model and of Cloudflare Clef-Flash, each with and without the vision encoder. Two further regimes were run: the vision-tower control with a linear head, and the full fine-tune of Liquid d1-omni-600M. Optimization used AdamW with linear warm-up, cosine decay and gradient-norm clipping at 1.0. LoRA weights were kept in single precision while the frozen backbone ran in bfloat16, and the connector between vision tower and language model carried no adapter in either LoRA configuration of Liquid d1-3B.

#### Calibration, abstention and the official metrics

Post-hoc calibration was fitted on the validation partition only, per criterion, on each model’s final logit: temperature scaling for the models trained here and Platt scaling for the zero-shot decision models.

$$p_{ji}=\sigma\left( z_{ji}/T_{i} \right),\text{ }p_{ji}=\sigma\left( a_{i}z_{ji}+b_{i} \right)$$

(1)

Both maps were fitted by minimizing the negative log-likelihood of the majority-vote label on the validation frames. No calibration was fitted for the two released models. The PercEVA-CVS training and model-selection partitions contained our validation clips; the corresponding overlap for EdgeCVS-5M could not be verified. Each criterion was also reported in three states, with the band $\left[ l_{i},u_{i} \right]$ chosen on validation by grid search. The chosen band maximized validation coverage subject to at most 5% selective error on validation and at least 0.5 validation coverage. These are algorithm-selection constraints, not prospectively validated clinical safety thresholds.

$$\hat{s}_{ji}=\left\{ \begin{matrix} \text{satisfied} & p_{ji}\geq u_{i} \\ \text{not satisfied} & p_{ji}\leq l_{i} \\ \text{indeterminate} & \text{otherwise} \end{matrix} \right.$$

(2)

Calibration error was the positive-class expected calibration error, the bin-weighted absolute difference between the mean predicted probability $\bar{p}_{ib}$ and the observed frequency $\bar{y}_{ib}$ of bin $b$, computed with 15 equal-width bins and, separately, with equal-mass bins.

$$\text{ECE}_{i}=\sum_{b=1}^{B} \frac{n_{b}}{N}\left| \bar{p}_{ib}-\bar{y}_{ib} \right|$$

(3)

Selective prediction ranked frames by their distance from the validation max-F1 threshold $\tau_{i}$ on the logit scale.

$$\kappa_{ji}=\left| \text{logit}\left( p_{ji} \right)-\text{logit}\left( \tau_{i} \right) \right|$$

(4)

The area under the risk-coverage curve (AURC) rises with the error at full coverage, so it was not compared between criteria of different prevalence. Sub-challenge C of the official evaluation scores a soft minimum of mAP over ten organizer-defined variant sets, which for ten ordered values $\text{mAP}^{\left( 1 \right)}\leq\cdots\leq\text{mAP}^{\left( 10 \right)}$ is the second-lowest of them.

$$\text{mAP}_{\text{min}}^{\text{soft}}=\text{mAP}^{\left( 2 \right)}$$

(5)

#### Audit trail and provenance

Every model was loaded at a pinned Hugging Face Hub revision, listed with its parameter count in Supplementary Table S4. All runs used one workstation: an AMD Ryzen 9 9900X with 123 GiB of memory and one RTX 5090 graphics processing unit of 31.3 GiB, under Ubuntu 24.04. Software versions were Python 3.12.3, PyTorch 2.14.1, transformers 5.19.0, PEFT 0.21.2, timm 1.0.30, scikit-learn 1.9.1 and PyAV 19.0.1. Each run directory holds a provenance file recording the configuration, a hash of the source tree, the hash of the data manifest and the model revision, and random seeds were fixed at 20261011 unless stated. A machine reboot on 14 October 2026 ended the first attempt at the Clef-Flash vision-encoder LoRA, which was repeated in full on 15 October 2026, so none of the partial run’s outputs is reported. The augmentation defect described in the main Methods was found and corrected on 13 October 2026.

#### Sensitivity analyses

Selected comparisons were examined using earlier repeated-augmentation runs and the 274 test clips without a copy in the official training split. Additional checks included resampling of the 18 anonymized country codes instead of cases, available seed repeats, and alternative wording of the three zero-shot questions. On the 274-clip subset without copies in the official training split (267 cases; 4,932 frames), Clef-Flash achieved mAP 0.635 versus 0.587 for EVA-02-L, a paired difference of +0.048 (95% CI +0.018 to +0.078) from 2,000 case-level bootstrap resamples. Country-level paired analyses did not cover Clef-Flash, so geographic robustness of the advantage remains unestablished. After review, two further seeds of the final Clef-Flash configuration were trained and evaluated on SAGES and on both external datasets, together with the two existing extra seeds of EVA-02-L. The new Clef-Flash seeds scored 0.629 and 0.631 (mean of three 0.633, SD 0.005; Supplementary Table S16). Seed-matched differences from EVA-02-L were +0.044, +0.035 and +0.042, and all nine seed pairings lay between +0.035 and +0.049 with intervals excluding zero. Differences from EdgeCVS-5M were −0.027, −0.036 and −0.034, the last two with intervals excluding zero. Seed-matched external differences from EVA-02-L were +0.076, +0.067 and +0.040 on the Endoscapes test split and +0.030, +0.059 and +0.010 on Cholec80-CVS.

#### Models audited but not run, and further model families

Several additional decision models were considered but not run. A public Apache-2.0 checkpoint for pplx-decider v1.1 was identified, but running it would have required custom non-causal attention code and additional engineering; it was not evaluated. GPT-6 Luna, Inception Mercury Decide, TypeSafe Jev 1.13, Microsoft Decision-1 and Upstage Solar Decide were listed in the model registry, but no open checkpoints were verified for these models, and the available records do not establish a completed availability audit. The recorded repository check for Mistral Large 4 returned no accessible weights (HTTP 404); it was not evaluated. Two further families are reported only as ablations in the main text. The first gave Liquid d1-3B a multi-image state, a causal window of one-per-second frames; the second added to the encoders an auxiliary patch-level head trained on the Endoscapes bounding boxes. Their training and evaluation settings are in the supplementary tables.

#### Secondary and exploratory results

Test mAP with its interval for every model is plotted in Supplementary Figure S1, and average precision by criterion in Supplementary Figure S2. Per-criterion operating points at both validation thresholds, with sensitivity, specificity, precision, F1, the false-positive rate and the confusion matrix of every model, are given in Supplementary Table S14. Clip-level endpoints and the intervals resampled over country codes are in Supplementary Table S15, and the frozen-backbone runs, the zero-shot variants, the seed repeats and the repeated-augmentation runs in Supplementary Table S16. The ablations are in Supplementary Table S17. Complete-CVS operating points at four settings, paired differences in complete-CVS average precision and call rates by rater agreement are in Supplementary Tables S18, S19 and S20, and the sequence of all SAGES test evaluations in Supplementary Table S21. Example test frames chosen by fixed rules are in Supplementary Figure S7. Reliability diagrams are shown in Supplementary Figure S3, risk-coverage curves in Supplementary Figure S4, the temporal-window result in Supplementary Figure S5 and the precision-recall curves per criterion in Supplementary Figure S6.

### Supplementary Figures

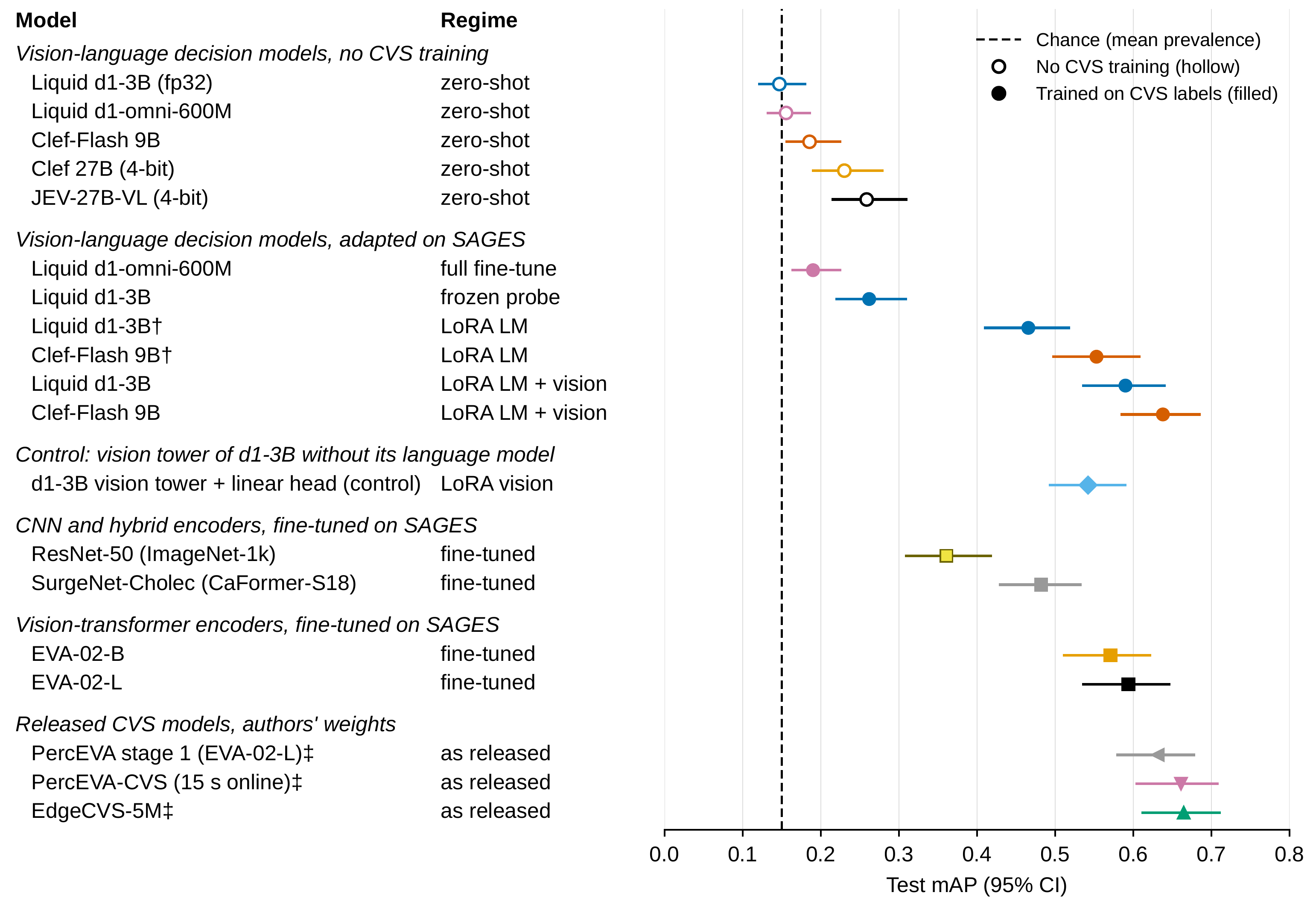

**Supplementary Figure S1:** **Test mean average precision by model.** Models grouped as in Supplementary Table S4; horizontal bars are 95% percentile intervals from 1,000 case-level bootstrap resamples; the dashed line is the chance level (0.150). *Source: Study analyses of the datasets and model outputs described in the Supplementary Methods.*

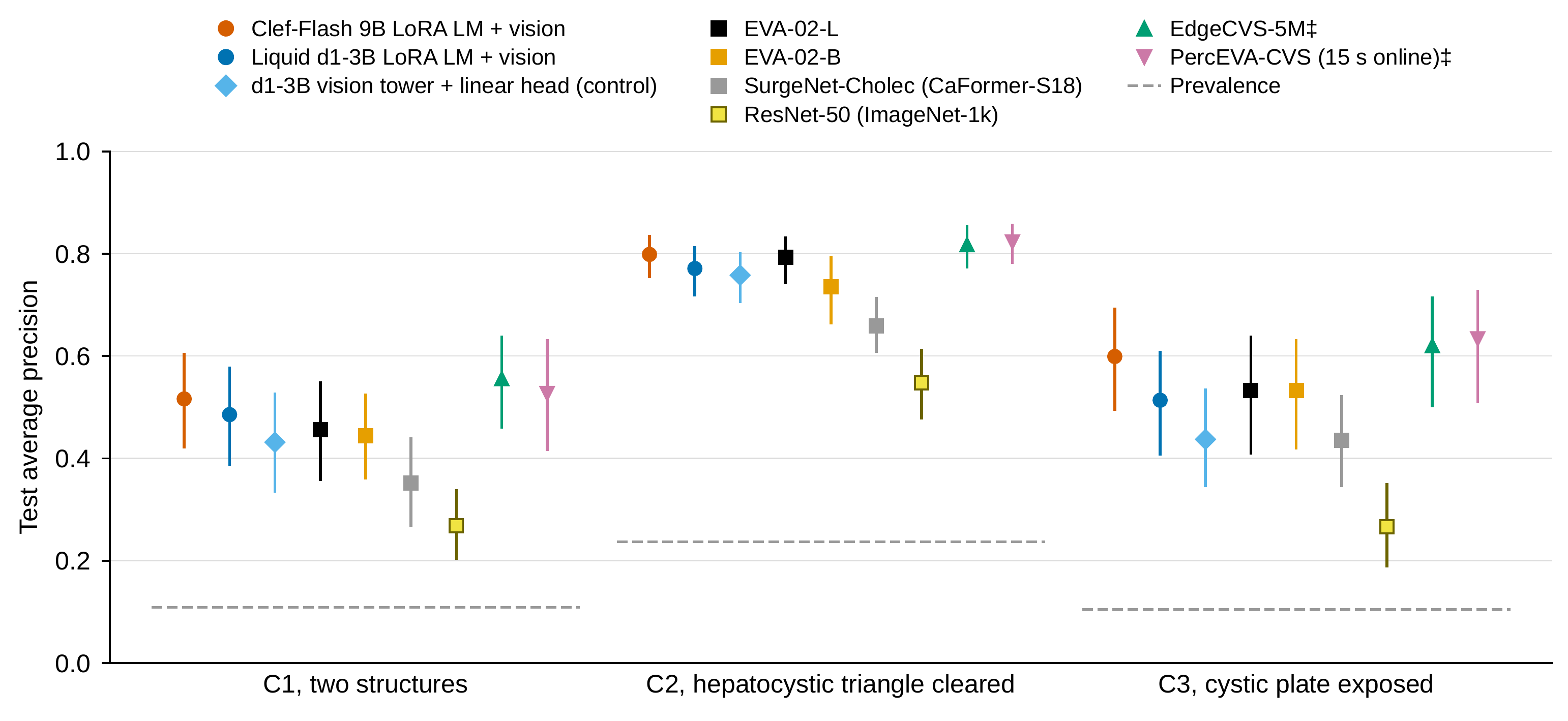

**Supplementary Figure S2:** **Average precision by criterion.** Dashed lines mark each criterion’s prevalence in the test set. *Source: Study analyses of the datasets and model outputs described in the Supplementary Methods.*

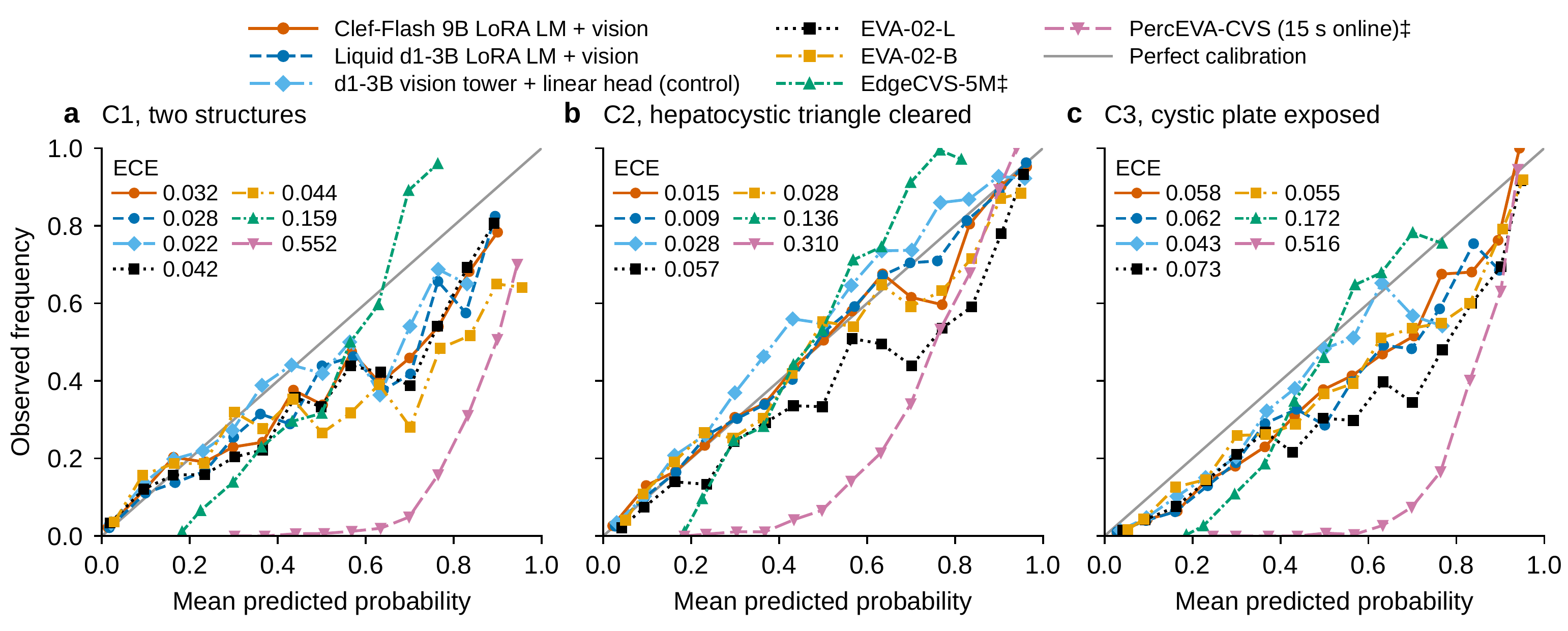

**Supplementary Figure S3:** **Reliability diagrams by criterion.** Observed frequency against mean predicted probability using 15 equal-width bins. Models trained in this study were temperature-scaled on validation; released models are shown without post-hoc calibration. *Source: Study analyses of the datasets and model outputs described in the Supplementary Methods.*

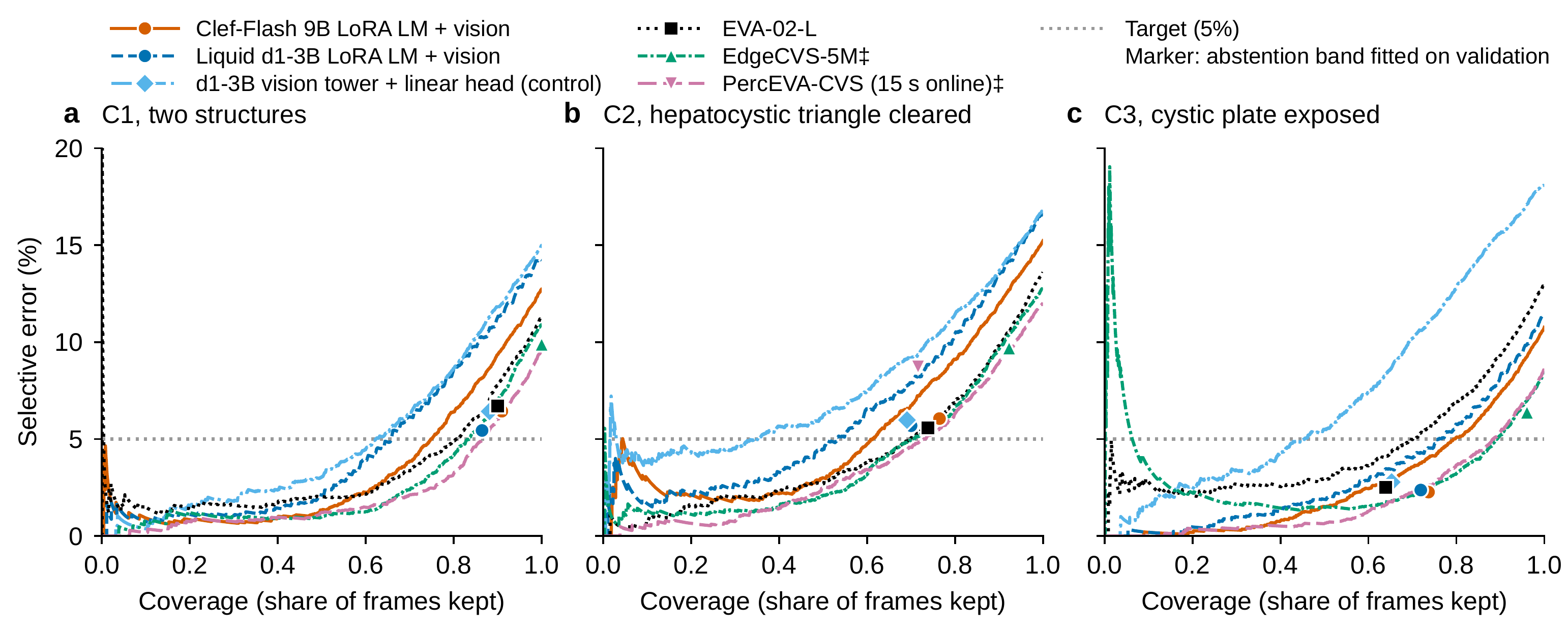

**Supplementary Figure S4:** **Risk-coverage curves per criterion.** Confidence is the distance from the validation threshold on the logit scale; markers show the validation-fitted abstention band applied to the test set. *Source: Study analyses of the datasets and model outputs described in the Supplementary Methods.*

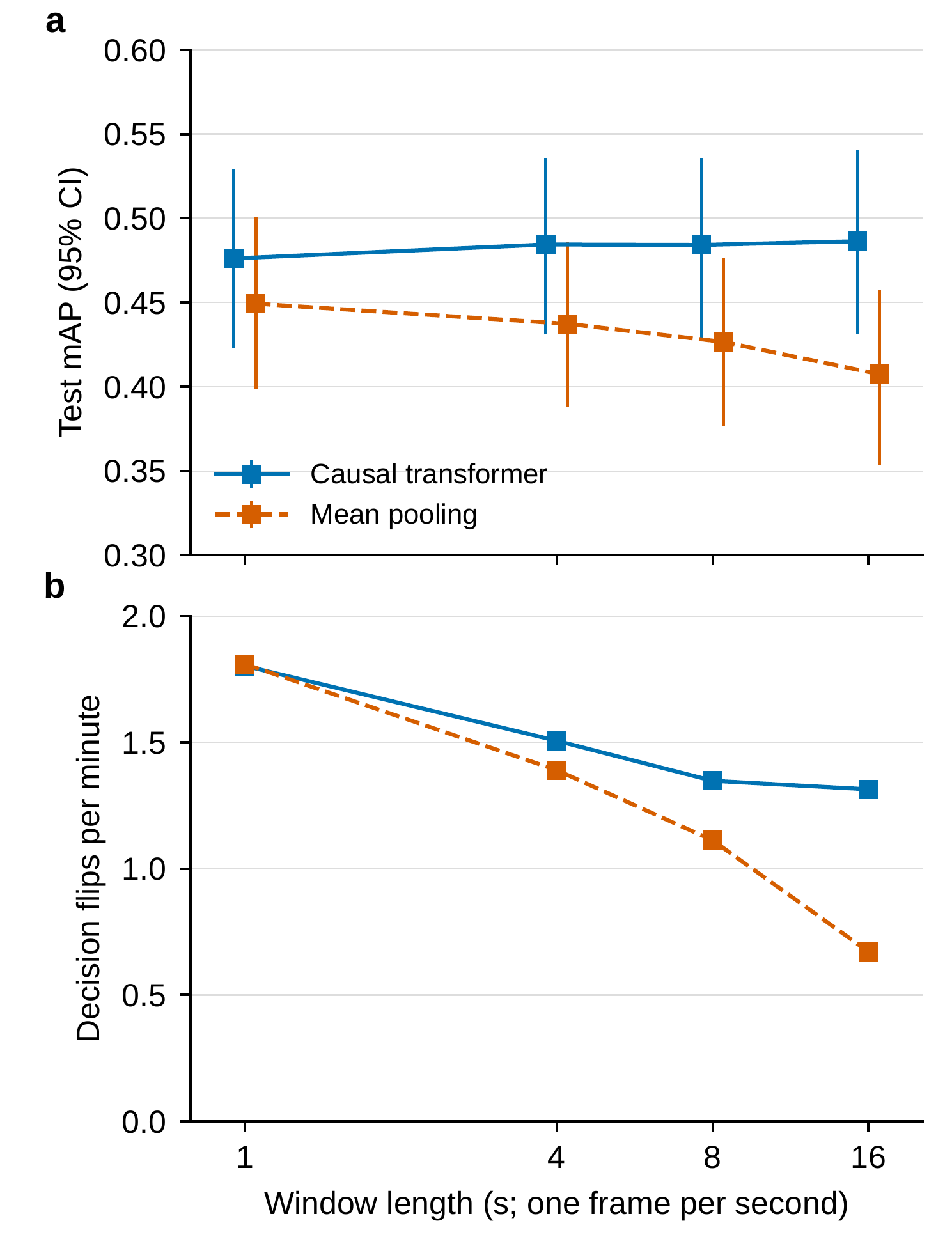

**Supplementary Figure S5:** **Temporal window length.** (a) Test mAP and 95% confidence intervals for a causal transformer and order-free mean pooling over 1 to 16 seconds of frozen embeddings. (b) Decision flips per minute across the same window lengths. *Source: Study analyses of the datasets and model outputs described in the Supplementary Methods.*

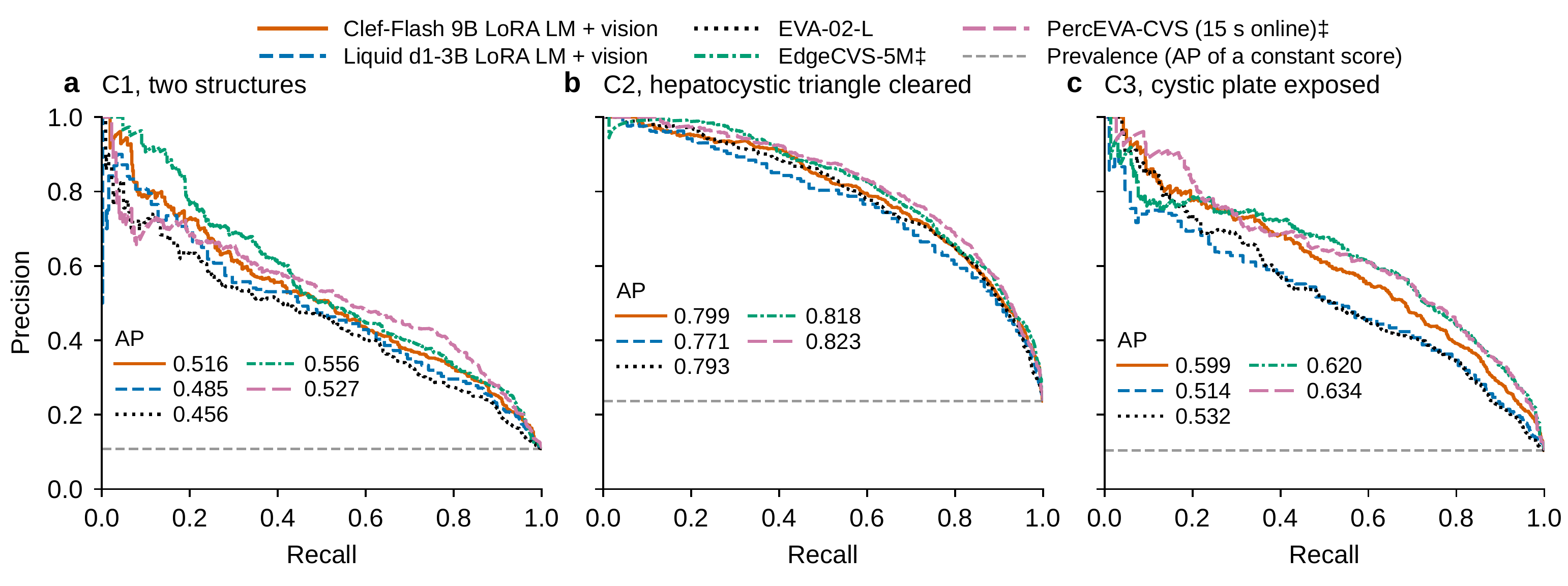

**Supplementary Figure S6:** **Precision-recall curves per criterion.** SAGES test set (5,400 frames); dashed lines mark the prevalence of each criterion. *Source: Study analyses of the datasets and model outputs described in the Supplementary Methods.*

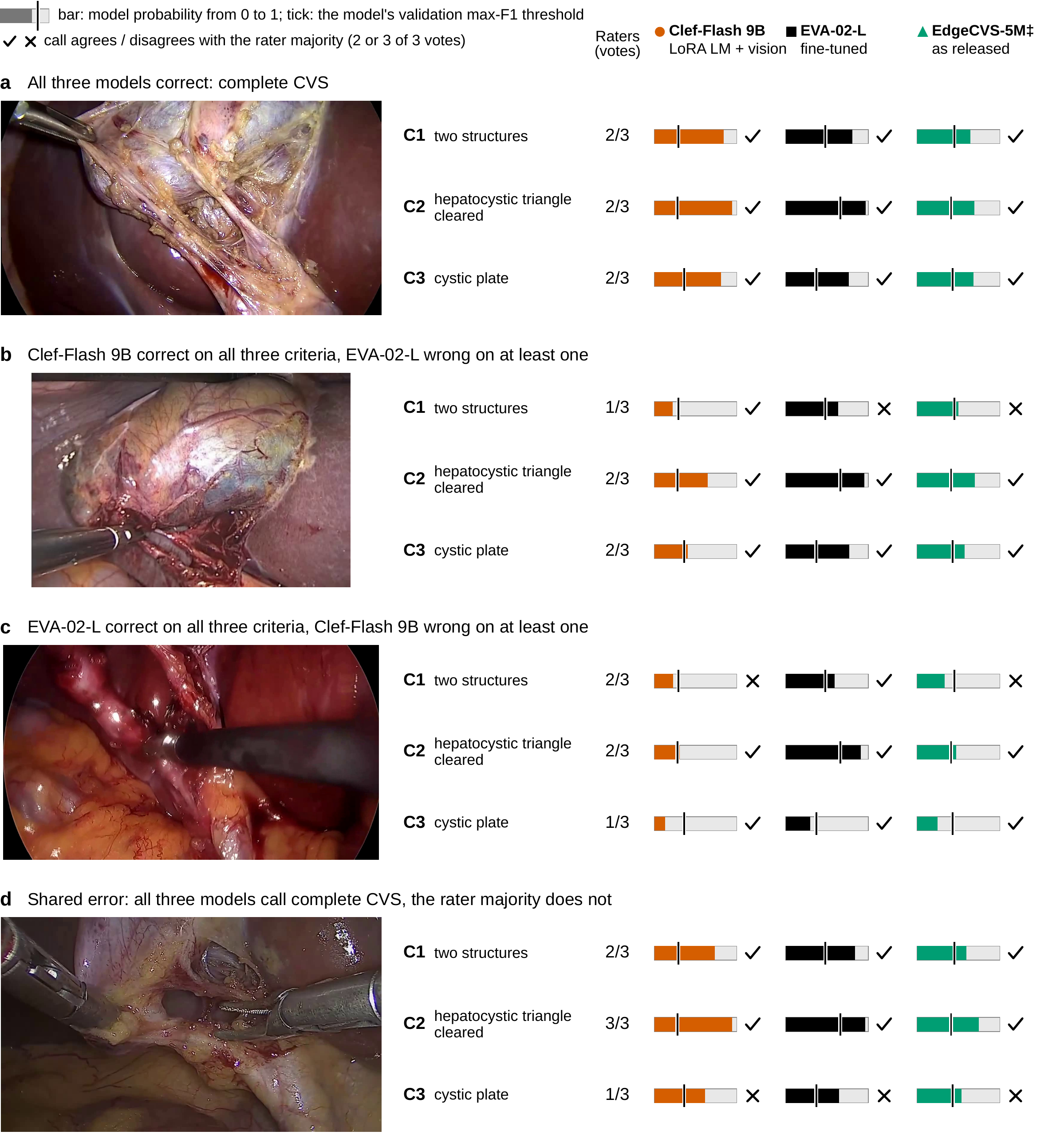

**Supplementary Figure S7:** **Example test frames.** Frames chosen by fixed rules with a fixed random seed: (a) all three models correct on a complete-CVS frame; (b) Clef-Flash 9B correct on all criteria and EVA-02-L wrong on at least one; (c) the reverse; (d) a frame called complete CVS by all three models that is not complete CVS by the rater majority. Bars show each model’s probability per criterion against its validation max-F1 threshold (tick); a check or cross marks agreement with the majority of the three raters, whose votes are given. Frames were drawn at random (seed 20261017) from the frames meeting each rule in the 274 test clips without a copy in the training split; the area outside the circular endoscopic field was masked. ^‡^EdgeCVS-5M was evaluated using released pretrained weights; thresholds were selected on our validation partition, but overlap with its original training clips could not be verified. Source frames: SAGES CVS Challenge 2024 dataset (Alapatt et al.), distributed under CC BY-NC 4.0; model predictions, annotations and panel layout: present study.

### Supplementary Tables

**Supplementary Table S1:** **Datasets and partitions.** Frames and prevalence of each criterion by set. *Source: Study analyses of the datasets and model outputs described in the Supplementary Methods.*

| **Set** | **Clips or videos** | **Cases** | **Frames** | **C1 (%)** | **C2 (%)** | **C3 (%)** | **Complete CVS (%)** |
| --- | --- | --- | --- | --- | --- | --- | --- |
| *SAGES CVS 2024 (partitions of this study)* | | | | | | | |
| Training | 537 | 507 | 9,666 | 13.1 | 24.8 | 14.8 | 6.2 |
| Validation | 134 | 127 | 2,412 | 9.5 | 20.1 | 15.5 | 4.9 |
| Official test | 300 | 293 | 5,400 | 10.9 | 23.7 | 10.4 | 3.4 |
| Excluded^a^ | 29 | 26 | 522 | 16.5 | 29.5 | 18.6 | 10.3 |
| *External sets (evaluation only)* | | | | | | | |
| Cholec80-CVS^b^ | 79 | 79 | 15,890 | 3.2 | 0.57 | 1.2 | 0.23 |
| Endoscapes test^c^ | 40 | 40 | 1,799 | 23.5 | 16.8 | 27.8 | 7.6 |

Prevalence is the share of frames whose majority label is positive; complete CVS means that all three criteria are achieved. Cases are groups of clips that share footage. The official test set was left unchanged; complete CVS is present in 184 of its frames, in 40 clips. External sets were used for evaluation only. For reference, the official 700-clip training split has 12.6, 24.1 and 15.1% (complete CVS 6.1%). C1, two structures; C2, hepatocystic triangle cleared; C3, cystic plate exposed. ^a^Official training clips that duplicate test footage, excluded from training and validation. ^b^Scored seconds (one annotated second every 5 s) of 79 videos; one consensus rating per criterion on a 0 to 2 scale, binarised as achieved = 2; complete CVS in 37 frames. ^c^Official test split, CVS key frames with three annotators’ votes.

**Supplementary Table S2:** **Questions posed to the vision-language decision models.** The state text, each question and its true and false criteria, as passed to the models. *Source: Study analyses of the datasets and model outputs described in the Supplementary Methods.*

| **Item** | **Text** |
| --- | --- |
| *Questions used in every run* | |
| State | A single frame from a laparoscopic cholecystectomy video, during dissection of the hepatocystic triangle. Judge only what is visible in this frame. |
| C1, question | Criterion C1 of the critical view of safety: are two and only two tubular structures, the cystic duct and the cystic artery, clearly seen entering the gallbladder? |
| C1, true criterion | Exactly two tubular structures are clearly visible connecting to the gallbladder. |
| C1, false criterion | The structures are not both visible, are obscured, or more or fewer than two are seen. |
| C2, question | Criterion C2 of the critical view of safety: has the hepatocystic triangle been cleared of fat and fibrous connective tissue? |
| C2, true criterion | The hepatocystic triangle is cleared so that the space between the structures is open. |
| C2, false criterion | Fat or fibrous tissue still fills the hepatocystic triangle, or it is not visible. |
| C3, question | Criterion C3 of the critical view of safety: has the lower third of the gallbladder been separated from the liver bed, exposing the cystic plate? |
| C3, true criterion | The lower part of the gallbladder is lifted off the liver and the cystic plate is exposed. |
| C3, false criterion | The gallbladder is still attached to the liver bed or the cystic plate is not visible. |
| *Variants used only in sensitivity runs* | |
| Four-frame state | Consecutive frames, one per second and oldest first, from a laparoscopic cholecystectomy video during dissection of the hepatocystic triangle. The LAST image is the current frame. Judge the current frame, using the earlier frames only as context for what has already been dissected. |
| C1, short question | Are two and only two tubular structures (cystic duct and cystic artery) seen entering the gallbladder? |
| C2, short question | Has the hepatocystic triangle been cleared of fat and fibrous tissue? |
| C3, short question | Has the lower third of the gallbladder been separated from the liver bed, exposing the cystic plate? |

Each question is of yes/no type; the true and false criteria describe the two answers, and the model returns P(yes). The questions ask what is visible in the frame, not whether it is safe to clip or divide. The short wording was used only as a zero-shot prompt-sensitivity check, and the four-frame state only in the d1-3B four-frame runs. C1, two structures; C2, hepatocystic triangle cleared; C3, cystic plate exposed. Texts are reproduced verbatim from the study code.

**Supplementary Table S3:** **Training settings by regime.** *Source: Study analyses of the datasets and model outputs described in the Supplementary Methods.*

| **Regime** | **What is trained** | **Settings** |
| --- | --- | --- |
| Frozen encoder + head | Head only (layer normalisation, dropout 0.1, linear; 0.002 to 0.010 M), on embeddings cached once without augmentation | Learning rate 1 × 10^−3^, weight decay 1 × 10^−4^, batch 256, at most 60 epochs, patience 10, warm-up 2% of steps |
| Fine-tuned encoder | Encoder and head (dropout 0.2), with augmentation; 23.2 to 304.1 M | Learning rate 5 × 10^−5^ for the encoder (2 × 10^−5^ for EVA-02-B and EVA-02-L) and 1 × 10^−3^ for the head, weight decay 0.05, batch 32 (16 for EVA-02-B; 8 × accumulation 2 with gradient checkpointing for EVA-02-L), at most 15 epochs, patience 4, warm-up 5% |
| Liquid d1-3B, frozen probe | One probe per criterion (layer normalisation, linear) on the final hidden state at that criterion’s answer slot; 0.01 M | As frozen encoder + head (learning rate 1 × 10^−3^, weight decay 1 × 10^−4^, batch 256, patience 10), at most 80 epochs |
| Liquid d1-3B, LoRA LM | LoRA on the 166 linear layers of the language model (attention, convolution projections, MLP); vision tower and connector frozen; native logit; 24.5 M | Rank 16, α 32, dropout 0.05; learning rate 1 × 10^−4^, no weight decay, batch 4 × accumulation 4, 2 epochs, gradient checkpointing, bf16 |
| Liquid d1-3B, LoRA LM + vision | As LoRA LM, plus LoRA on the SigLIP2 vision tower (328 adapted layers); connector frozen; 33.2 M | Rank 16, α 32, dropout 0.05; learning rate 1 × 10^−4^, no weight decay, batch 4 × accumulation 4, 2 epochs, gradient checkpointing, bf16 |
| Clef-Flash 9B, LoRA LM | LoRA on the 200 linear layers of the language model (softmax-attention q, k, v, o; linear-attention projections; MLP); vision encoder and joint schema head frozen; native logit; 40.1 M | Rank 16, α 32, dropout 0.05; learning rate 1 × 10^−4^, no weight decay, batch 1 × accumulation 16, 2 epochs, gradient checkpointing, bf16 |
| Clef-Flash 9B, LoRA LM + vision | As LoRA LM, plus LoRA on the vision-encoder blocks (attention qkv, proj; MLP; 308 adapted layers); merger and joint schema head frozen; 47.8 M | Rank 16, α 32, dropout 0.05; learning rate 1 × 10^−4^, no weight decay, batch 1 × accumulation 16, 2 epochs, gradient checkpointing, bf16 |
| d1-3B vision tower + linear head (control) | LoRA on the 162 linear layers of the SigLIP2 tower and a new three-logit head (layer normalisation, dropout, linear); language model not used; 8.7 M | Rank 16, α 32, dropout 0.05; learning rate 1 × 10^−4^ (1 × 10^−3^ for the head), no weight decay, batch 4 × accumulation 4, 2 epochs, gradient checkpointing, bf16; head dropout 0.2 |
| Liquid d1-omni-600M, full fine-tune | All parameters, on the native decision-head logit; 587.1 M | Learning rate 2 × 10^−5^, weight decay 0.01, batch 1 × accumulation 16, at most 4 epochs, patience 2, fp32 (no autocast) |
| EVA-02-B and EVA-02-L with anatomy boxes | Encoder, CVS head and an auxiliary patch head on Endoscapes box frames (1,212 training frames); 86.4 and 304.1 M | As the fine-tuned encoder of the same size; anatomy batch 8 (EVA-02-B) or 4 (EVA-02-L) per step, auxiliary loss weight 0.5 |
| Augmentation | Fine-tuned encoders, anatomy-assisted encoders and every LoRA or full fine-tune run; not frozen backbones, probes or temporal heads | Rotation ±10 degrees, isotropic scale 0.9 to 1.1, brightness and contrast ±15%, saturation ±10%, Gaussian blur with probability 0.1; no horizontal flip; drawn anew every epoch in the corrected runs |
| Calibration | One map per criterion on the final logit, fitted on the validation partition only | Temperature scaling for models trained on our training partition; Platt scaling for zero-shot models; none for the released models; negative log-likelihood of the majority label, L-BFGS-B |

AdamW, linear warm-up then cosine decay, gradient-norm clipping at 1.0, bf16 autocast unless stated. The checkpoint with the highest validation mAP was kept; training stopped when it had not improved for the stated number of epochs (patience). Seed 20261011 unless stated; the corrected d1-3B LoRA LM + vision, EVA-02-B and EVA-02-L runs were repeated with seeds 1 and 2 and identical settings. The connector between vision tower and language model was frozen in every LoRA run. Trained parameters in millions (M). LoRA, low-rank adaptation; LM, language model; MLP, multilayer perceptron; mAP, mean average precision over C1 to C3.

**Supplementary Table S4:** **Models compared.** Parameters as loaded and parameters updated on SAGES. *Source: Study analyses of the datasets and model outputs described in the Supplementary Methods.*

| **Model (revision)** | **Architecture** | **Parameters (M)** | **Regimes evaluated** | **Trained (M)** |
| --- | --- | --- | --- | --- |
| *Vision-language decision models* | | | | |
| Liquid d1-3B (051bcc4) | SigLIP2 vision encoder + LFM2.5 language model | 3,123.5 | zero-shot; frozen probe; LoRA LM; LoRA LM + vision; LoRA vision (control) | 0; <0.1; 24.5; 33.2; 8.7 |
| Liquid d1-omni-600M (02b55d7) | SigLIP2 vision encoder + LFM2.5 bidirectional encoder + decision head | 587.1 | zero-shot; full fine-tune | 0; 587.1 |
| Clef-Flash 9B (8b2e5fd) | vision encoder + Qwen3.5-9B language model + joint schema head | 9,531.6 | zero-shot; LoRA LM; LoRA LM + vision | 0; 40.1; 47.8 |
| Clef 27B (0b33120) | Qwen3.8-27B + joint schema head | 27,360.0 | zero-shot, 4-bit | 0 |
| JEV-27B-VL (fee8c1d) | Qwen3.8-27B + LoRA decision adapter | 27,780.0 | zero-shot, 4-bit | 0 |
| *CNN and hybrid encoders* | | | | |
| ResNet-50 (ImageNet-1k) | CNN | 23.5 | frozen + head; fine-tuned | <0.1; 23.5 |
| SurgeNet-Cholec (CaFormer-S18; cc21f4a) | hybrid (convolution, then attention) | 23.2 | frozen + head; fine-tuned | <0.1; 23.2 |
| SurgeNetXL (CaFormer-S18; cc21f4a) | hybrid (convolution, then attention) | 23.2 | frozen + head | <0.1 |
| *Vision-transformer encoders* | | | | |
| EVA-02-B/14, 448 px | vision transformer | 86.4 | frozen + head; fine-tuned; fine-tuned with anatomy boxes | <0.1; 86.4; 86.4 |
| EVA-02-L/14, 448 px | vision transformer | 304.1 | fine-tuned; fine-tuned with anatomy boxes | 304.1; 304.1 |
| V-JEPA 2 ViT-L (b3c1679) | vision transformer | 326.0 | frozen + head | <0.1 |
| *Released CVS models* | | | | |
| PercEVA-CVS (EVA-02-L/14 + temporal Perceiver; 725389c)^‡^ | vision transformer + temporal Perceiver | 331.6 | as released (stage 1 alone and 15 s online) | NA |
| EdgeCVS-5M (EdgeNeXt-Small; b3874c1)^‡^ | hybrid (EdgeNeXt) | 5.3 | as released; backbone frozen + head | NA; <0.1 |

Revisions are the first seven characters of the pinned Hugging Face commit (for PercEVA-CVS, of the authors’ code repository). Parameters are counted as loaded for the inference benchmark (LoRA adapters merged into the base weights); those of the 27B models are the counts of the released checkpoints, which were run with 4-bit weights. Trained (M) lists, in the order of the regimes, the parameters updated on SAGES; 0 for zero-shot runs. Timm weights: resnet50.a1_in1k, eva02_base_patch14_448.mim_in22k_ft_in22k_in1k and eva02_large_patch14_448.mim_m38m_ft_in22k_in1k. SurgeNet-Cholec has 23.2 M parameters as loaded here, while its paper prints 24.3 M. CNN, convolutional neural network; hybrid, convolution-attention hybrid: CaFormer-S18 uses convolutional token mixers in its first two stages and self-attention in its last two, and EdgeNeXt combines convolution and attention blocks. The frame encoder of PercEVA-CVS is EVA-02-L (304.1 M). Anatomy boxes: auxiliary box supervision from Endoscapes during fine-tuning. LoRA, low-rank adaptation; LM, language model; NA, not applicable (released weights, not trained here). ^‡^Released model evaluated with authors’ weights; PercEVA-CVS used 500 training and 200 selection clips (including our validation clips), while the exact EdgeCVS-5M training split is unverified.

**Supplementary Table S5:** **Reliability of the reference standard.** Agreement between two independent three-rater panels that labelled the same duplicated footage, and agreement among the three raters of a frame. *Source: Study analyses of the datasets and model outputs described in the Supplementary Methods.*

| **Measure** | **C1** | **C2** | **C3** | **Complete CVS** |
| --- | --- | --- | --- | --- |
| Agreement of the two panels’ majority labels | 0.868 | 0.858 | 0.874 | 0.932 |
| Cohen’s *κ* of the majority labels, panel A against panel B | 0.479 | 0.675 | 0.614 | 0.499 |
| AP of panel A’s vote fraction against panel B’s majority label | 0.508 | 0.803 | 0.644 | NA |
| Fleiss’ *κ* of the three raters within a frame, test split | 0.393 | 0.519 | 0.446 | NA |

AP, average precision; NA, not applicable. C1, two structures; C2, hepatocystic triangle cleared; C3, cystic plate exposed; complete CVS, all three. Duplicated footage (67 groups, 140 clips; 26 of 300 test clips with a copy in the official training split) was annotated independently under each clip identifier, giving 1,077 matched frame pairs labelled by two different three-rater panels (A and B). Agreement is the share of these pairs whose two majority labels are the same. The panels may share raters. The vote fraction takes only four values, so ties lower its AP. This is a reference point, not a formal ceiling.

**Supplementary Table S6:** **Paired differences in test mAP.** Each fine-tuned vision-language decision model minus each comparator, scored on the same resampled cases. *Source: Study analyses of the datasets and model outputs described in the Supplementary Methods.*

|  | **Model minus comparator, difference in test mAP (95% CI)** | |
| --- | --- | --- |
| **Comparator** | **Clef-Flash 9B, LoRA LM + vision** | **Liquid d1-3B, LoRA LM + vision** |
| EVA-02-L | +0.044 (+0.015 to +0.076) | −0.004 (−0.033 to +0.028) |
| EVA-02-B | +0.067 (+0.037 to +0.101) | +0.019 (−0.010 to +0.051) |
| SurgeNet-Cholec (CaFormer-S18) | +0.156 (+0.118 to +0.194) | +0.108 (+0.068 to +0.146) |
| ResNet-50 (ImageNet-1k) | +0.277 (+0.233 to +0.322) | +0.229 (+0.184 to +0.274) |
| PercEVA stage 1 (EVA-02-L)^‡^ | +0.007 (−0.030 to +0.037) | −0.041 (−0.079 to −0.009) |
| PercEVA-CVS (15 s online)^‡^ | −0.023 (−0.059 to +0.010) | −0.071 (−0.107 to −0.036) |
| EdgeCVS-5M^‡^ | −0.027 (−0.058 to +0.006) | −0.075 (−0.107 to −0.040) |
| Liquid d1-3B, LoRA LM + vision | +0.048 (+0.027 to +0.069) | NA |
| d1-3B vision tower + linear head (control) | +0.096 (+0.065 to +0.123) | +0.048 (+0.019 to +0.074) |
| Same model, LoRA LM only^†^ | NA | +0.124 (+0.093 to +0.151) |
| Clef-Flash 9B, LoRA LM only^†^ | +0.085 (+0.058 to +0.111) | NA |
| Clef-Flash 9B, LoRA LM only, augmentation-matched | +0.078 (+0.053 to +0.103) | NA |

mAP, mean average precision over C1 to C3; CI, confidence interval; LoRA, low-rank adaptation; LM, language model; NA, not applicable or no relevant within-family comparison. Intervals are 95% percentile intervals from 2,000 paired resamples of the 293 test cases. No equivalence margin was defined, so an interval that includes zero means no demonstrated difference. ^†^Run with the repeated-augmentation defect for which no corrected run exists. ^‡^Released model evaluated with authors’ weights; PercEVA-CVS used 500 training and 200 selection clips (including our validation clips), while the exact EdgeCVS-5M training split is unverified; independence of its validation numbers from original training cannot be verified.

**Supplementary Table S7:** **Share of frames classified correctly at the validation thresholds.** Calls on the 5,400 test frames at each model’s validation max-F1 threshold for each criterion, against the majority label, beside a rule that never answers achieved. *Source: Study analyses of the datasets and model outputs described in the Supplementary Methods.*

|  | **Frames right (%)** | | |  |  |  |  |
| --- | --- | --- | --- | --- | --- | --- | --- |
| **Model** | **C1** | **C2** | **C3** | **Mean of three (%, 95% CI)** | **All three right (%, 95% CI)** | **Positives found (%) C1 / C2 / C3** | **Balanced accuracy (%)** |
| Rule: never “achieved” | 89.1 | 76.3 | 89.6 | 85.0 (82.7–87.2) | 72.0 (68.3–75.5) | 0.0 / 0.0 / 0.0 | 50.0 |
| *Vision-language decision models, no CVS training* | | | | | | | |
| Liquid d1-3B (fp32), zero-shot | 31.3 | 25.0 | 48.2 | 34.9 (32.5–37.5) | 6.0 (4.6–7.4) | 81.1 / 96.2 / 59.3 | 51.9 |
| JEV-27B-VL (4-bit), zero-shot | 75.2 | 66.5 | 64.9 | 68.9 (66.7–70.8) | 40.5 (37.4–43.7) | 45.8 / 45.1 / 55.9 | 60.8 |
| *Vision-language decision models, adapted on SAGES* | | | | | | | |
| Liquid d1-omni-600M, full fine-tune | 58.6 | 48.1 | 39.5 | 48.7 (45.7–51.6) | 29.1 (26.2–32.1) | 43.6 / 70.3 / 75.6 | 54.4 |
| Liquid d1-3B^†^, LoRA LM | 88.3 | 80.3 | 80.4 | 83.0 (81.3–84.7) | 65.1 (61.9–68.4) | 39.7 / 71.4 / 63.3 | 72.3 |
| Clef-Flash 9B^†^, LoRA LM | 86.0 | 82.6 | 87.0 | 85.2 (83.7–86.7) | 68.9 (65.9–71.9) | 52.1 / 72.6 / 61.2 | 75.3 |
| Liquid d1-3B, LoRA LM + vision | 85.8 | 83.4 | 88.6 | 85.9 (84.3–87.4) | 69.7 (66.8–72.8) | 64.2 / 79.8 / 59.1 | 78.0 |
| Clef-Flash 9B, LoRA LM + vision | 87.3 | 84.8 | 89.2 | 87.1 (85.7–88.6) | 70.6 (67.6–73.6) | 59.6 / 80.4 / 68.9 | 79.5 |
| *Control: vision tower of d1-3B without its language model* | | | | | | | |
| d1-3B vision tower + linear head (control), LoRA vision | 85.0 | 83.2 | 81.9 | 83.4 (81.5–85.2) | 66.8 (63.6–70.1) | 57.1 / 80.0 / 72.1 | 77.5 |
| *CNN and hybrid encoders, fine-tuned on SAGES* | | | | | | | |
| ResNet-50 (ImageNet-1k), fine-tuned | 76.9 | 74.8 | 70.2 | 74.0 (72.1–75.8) | 51.9 (49.0–54.9) | 51.3 / 58.7 / 58.5 | 66.7 |
| SurgeNet-Cholec (CaFormer-S18), fine-tuned | 84.6 | 81.2 | 81.5 | 82.4 (80.6–84.2) | 65.7 (62.3–68.9) | 44.8 / 64.3 / 70.6 | 73.1 |
| *Vision-transformer encoders, fine-tuned on SAGES* | | | | | | | |
| EVA-02-B, fine-tuned | 87.1 | 85.5 | 88.8 | 87.1 (85.7–88.5) | 71.3 (68.6–74.1) | 52.8 / 71.8 / 57.8 | 76.0 |
| EVA-02-L, fine-tuned | 88.6 | 86.4 | 87.0 | 87.3 (85.8–88.8) | 71.8 (68.8–74.8) | 45.0 / 65.9 / 65.1 | 75.4 |
| *Released CVS models, authors’ weights* | | | | | | | |
| PercEVA-CVS (15 s online)^‡^, as released | 90.4 | 88.0 | 91.4 | 89.9 (88.5–91.2) | 76.1 (73.3–78.9) | 35.4 / 73.1 / 65.3 | 76.3 |
| EdgeCVS-5M^‡^, as released | 89.1 | 87.2 | 91.6 | 89.3 (87.9–90.5) | 74.9 (72.0–77.7) | 52.0 / 73.5 / 64.2 | 78.3 |

Accuracy must be read against the first row: only 10 to 24% of frames are positive, so the rule that never answers achieved is right on most decisions while finding no positive frame. Balanced accuracy (the mean of sensitivity and specificity) and average precision distinguish the models. Frames right, share of frames whose call equals the majority label; mean of three, over C1 to C3; all three right, frames with all three calls right; positives found, sensitivity. Thresholds are the validation max-F1 thresholds (those maximising F1, the harmonic mean of precision and sensitivity, on validation), applied unchanged. Intervals are 95% percentile intervals from 1,000 case-level bootstrap resamples. CI, confidence interval; LoRA, low-rank adaptation; LM, language model. ^†^Run with the repeated-augmentation defect for which no corrected run exists. ^‡^Released model evaluated with authors’ weights; PercEVA-CVS used 500 training and 200 selection clips (including our validation clips), while the exact EdgeCVS-5M training split is unverified; its validation thresholds are not independently held out.

**Supplementary Table S8:** **A second expert panel scored like a model on matched test frames.** Test frames whose content a second three-rater panel also labelled under another clip identifier, scored against the test frame’s majority label. *Source: Study analyses of the datasets and model outputs described in the Supplementary Methods.*

|  | **AP** | | |  |  |  |  |
| --- | --- | --- | --- | --- | --- | --- | --- |
| **Reader** | **C1** | **C2** | **C3** | **Mean AP (95% CI)** | **Difference to the panel (95% CI)** | ***κ* C1/C2/C3** | **Mean AP, copy in test** |
| Second expert panel (vote fraction) | 0.539 | 0.864 | 0.691 | 0.698 (0.545–0.761) | NA | 0.42/0.80/0.69 | 0.758 |
| *Vision-language decision models, adapted on SAGES* | | | | | | | |
| Clef-Flash 9B, LoRA LM^†^ | 0.509 | 0.796 | 0.578 | 0.628 (0.424–0.740) | −0.070 (−0.181 to +0.010) | 0.33/0.57/0.45 | 0.615 |
| Liquid d1-3B, LoRA LM + vision | 0.463 | 0.838 | 0.510 | 0.604 (0.421–0.719) | −0.094 (−0.190 to −0.0001) | 0.33/0.62/0.46 | 0.610 |
| Clef-Flash 9B, LoRA LM + vision | 0.479 | 0.886 | 0.694 | 0.686 (0.521–0.783) | −0.012 (−0.090 to +0.052) | 0.38/0.64/0.52 | 0.715 |
| *Control: vision tower of d1-3B without its language model* | | | | | | | |
| d1-3B vision tower + linear head (control) | 0.494 | 0.851 | 0.454 | 0.600 (0.447–0.726) | −0.098 (−0.190 to +0.037) | 0.32/0.59/0.29 | 0.541 |
| *Vision-transformer encoders, fine-tuned on SAGES* | | | | | | | |
| EVA-02-B | 0.365 | 0.700 | 0.656 | 0.574 (0.394–0.718) | −0.124 (−0.237 to +0.0004) | 0.21/0.61/0.50 | 0.675 |
| EVA-02-L | 0.382 | 0.837 | 0.660 | 0.626 (0.431–0.745) | −0.072 (−0.170 to +0.022) | 0.34/0.63/0.46 | 0.651 |
| *Released CVS models, authors’ weights* | | | | | | | |
| PercEVA-CVS (15 s online)^‡^ | 0.770 | 0.889 | 0.713 | 0.791 (0.625–0.870) | +0.093 (+0.024 to +0.150) | 0.68/0.75/0.67 | 0.835 |
| EdgeCVS-5M^‡^ | 0.645 | 0.902 | 0.711 | 0.752 (0.605–0.834) | +0.055 (+0.005 to +0.133) | 0.40/0.70/0.64 | 0.768 |

AP, average precision; mean AP, mean of the AP over C1 to C3; CI, confidence interval; LoRA, low-rank adaptation; LM, language model; NA, not applicable; *κ*, Cohen’s kappa of the binary call against the majority label. C1, two structures; C2, hepatocystic triangle cleared; C3, cystic plate exposed. The matched set holds 575 pairs of test frames (557 test frames in 24 cases) whose content a second three-rater panel also labelled under another clip identifier. Every reader is scored against the test frame’s majority label; the panel’s score is its vote fraction and its binary call its majority. A model’s binary call uses its validation max-F1 threshold. Intervals are 95% percentile intervals from 1,000 case-level bootstrap resamples, and differences (model minus panel) are paired over the 24 cases. 323 of the 575 pairs have their copy in the official SAGES training split; whether those copies were used to train the released models could not be established; “Mean AP, copy in test” is the mean AP on the 252 pairs whose copy is another test clip. The panels may share raters. ^†^Run with the repeated-augmentation defect for which no corrected run exists. ^‡^Released model evaluated with authors’ weights; PercEVA-CVS used 500 training and 200 selection clips (including our validation clips), while the exact EdgeCVS-5M training split is unverified; independence of its validation numbers from original training cannot be verified.

**Supplementary Table S9:** **Frames called complete CVS on the test set.** A frame is called complete CVS when all three criteria exceed their validation thresholds. *Source: Study analyses of the datasets and model outputs described in the Supplementary Methods.*

| **Model** | **Operating point** | **Called** | **TP** | **FP** | **PPV** | **Sensitivity** | **Clips with FP** |
| --- | --- | --- | --- | --- | --- | --- | --- |
| *Vision-language decision models, adapted on SAGES* | | | | | | | |
| Clef-Flash 9B, LoRA LM + vision | Max-F1 | 429 | 122 | 307 | 0.284 | 0.663 | 92 |
|  | Spec. ≥ 0.95 | 293 | 96 | 197 | 0.328 | 0.522 | 65 |
| Liquid d1-3B, LoRA LM + vision | Max-F1 | 458 | 115 | 343 | 0.251 | 0.625 | 98 |
|  | Spec. ≥ 0.95 | 304 | 96 | 208 | 0.316 | 0.522 | 62 |
| *Control: vision tower of d1-3B without its language model* | | | | | | | |
| d1-3B vision tower + linear head (control) | Max-F1 | 870 | 142 | 728 | 0.163 | 0.772 | 157 |
|  | Spec. ≥ 0.95 | 435 | 101 | 334 | 0.232 | 0.549 | 99 |
| *CNN and hybrid encoders, fine-tuned on SAGES* | | | | | | | |
| SurgeNet-Cholec (CaFormer-S18) | Max-F1 | 663 | 112 | 551 | 0.169 | 0.609 | 133 |
|  | Spec. ≥ 0.95 | 214 | 54 | 160 | 0.252 | 0.293 | 61 |
| ResNet-50 (ImageNet-1k) | Max-F1 | 784 | 91 | 693 | 0.116 | 0.495 | 193 |
|  | Spec. ≥ 0.95 | 179 | 40 | 139 | 0.223 | 0.217 | 71 |
| *Vision-transformer encoders, fine-tuned on SAGES* | | | | | | | |
| EVA-02-L | Max-F1 | 317 | 86 | 231 | 0.271 | 0.467 | 67 |
|  | Spec. ≥ 0.95 | 233 | 74 | 159 | 0.318 | 0.402 | 54 |
| EVA-02-B | Max-F1 | 376 | 99 | 277 | 0.263 | 0.538 | 87 |
|  | Spec. ≥ 0.95 | 275 | 74 | 201 | 0.269 | 0.402 | 70 |
| *Released CVS models, authors’ weights* | | | | | | | |
| EdgeCVS-5M^‡^ | Max-F1 | 284 | 95 | 189 | 0.335 | 0.516 | 61 |
|  | Spec. ≥ 0.95 | 341 | 104 | 237 | 0.305 | 0.565 | 75 |
| PercEVA-CVS (15 s online)^‡^ | Max-F1 | 207 | 81 | 126 | 0.391 | 0.440 | 41 |
|  | Spec. ≥ 0.95 | 298 | 103 | 195 | 0.346 | 0.560 | 57 |
| PercEVA stage 1 (EVA-02-L)^‡^ | Max-F1 | 183 | 73 | 110 | 0.399 | 0.397 | 38 |
|  | Spec. ≥ 0.95 | 301 | 94 | 207 | 0.312 | 0.511 | 68 |

Complete CVS (all three criteria achieved by the rater majority) is present in 184 of 5,400 test frames (3.4%) in 40 of 300 clips. Called, frames called complete CVS; TP, true positives (called frames with complete CVS); FP, false positives (called frames without complete CVS); PPV, positive predictive value (TP divided by called); sensitivity, TP divided by the 184 frames with complete CVS; clips with FP, number of the 300 test clips with at least one false-positive frame. Max-F1, per-criterion thresholds that maximise F1 on validation; spec. ≥ 0.95, per-criterion thresholds that give a validation specificity of at least 0.95. LoRA, low-rank adaptation; LM, language model. ^‡^Released model evaluated with authors’ weights; PercEVA-CVS used 500 training and 200 selection clips (including our validation clips), while the exact EdgeCVS-5M training split is unverified; PercEVA-CVS threshold selection used validation clips overlapping its original development data; overlap for EdgeCVS-5M could not be verified.

**Supplementary Table S10:** **Calibration and abstention on the test set.** Calibration error, Brier score and the abstention band of each criterion for the fine-tuned vision-language decision models, the vision-tower control, two fine-tuned encoders and two released CVS models. *Source: Study analyses of the datasets and model outputs described in the Supplementary Methods.*

|  |  |  |  | **Abstention band, applied to test** | | |  |
| --- | --- | --- | --- | --- | --- | --- | --- |
| **Model** | **Criterion** | **ECE** | **Brier** | **Lower, upper** | **Coverage** | **Selective error (%)** | **Flips per minute** |
| Clef-Flash 9B | C1 | 0.032 | 0.074 | 0.39, 0.81 | 0.91 | 6.4 | 1.52 |
| LoRA LM + vision | C2 | 0.015 | 0.094 | 0.24, 0.86 | 0.76 | 6.1 | 2.22 |
|  | C3 | 0.058 | 0.066 | 0.18, 0.88 | 0.74 | 2.3 | 1.42 |
| Liquid d1-3B | C1 | 0.028 | 0.076 | 0.29, 0.81 | 0.86 | 5.4 | 1.84 |
| LoRA LM + vision | C2 | 0.009 | 0.099 | 0.23, 0.91 | 0.70 | 5.7 | 2.28 |
|  | C3 | 0.062 | 0.073 | 0.19, 0.90 | 0.72 | 2.4 | 1.30 |
| d1-3B vision tower + | C1 | 0.022 | 0.078 | 0.25, 0.75 | 0.88 | 6.4 | 1.66 |
| linear head (control) | C2 | 0.028 | 0.103 | 0.16, 0.84 | 0.69 | 6.0 | 2.45 |
| LoRA vision | C3 | 0.043 | 0.075 | 0.14, 0.78 | 0.65 | 2.8 | 1.95 |
| EVA-02-L | C1 | 0.042 | 0.081 | 0.49, 0.90 | 0.90 | 6.7 | 1.09 |
| fine-tuned | C2 | 0.057 | 0.102 | 0.26, 0.93 | 0.74 | 5.6 | 1.70 |
|  | C3 | 0.073 | 0.078 | 0.10, 0.90 | 0.64 | 2.5 | 1.60 |
| EVA-02-B | C1 | 0.044 | 0.085 | 0.29, 0.76 | 0.91 | 7.8 | 1.51 |
| fine-tuned | C2 | 0.028 | 0.104 | 0.11, 0.90 | 0.68 | 6.5 | 2.12 |
|  | C3 | 0.055 | 0.071 | not met | NA | NA | 1.37 |
| EdgeCVS-5M^‡^ | C1 | 0.159 | 0.094 | 0.50, 0.50 | 1.00 | 9.9 | 1.18 |
| as released | C2 | 0.136 | 0.111 | 0.41, 0.54 | 0.92 | 9.7 | 1.73 |
|  | C3 | 0.172 | 0.089 | 0.44, 0.51 | 0.96 | 6.4 | 1.06 |
| PercEVA-CVS (15 s online)^‡^ | C1 | 0.552 | 0.383 | not met | NA | NA | 0.63 |
| as released | C2 | 0.310 | 0.201 | 0.50, 0.75 | 0.72 | 8.7 | 1.60 |
|  | C3 | 0.516 | 0.337 | not met | NA | NA | 0.89 |

ECE, expected calibration error, here of the positive class with 15 equal-width bins; Brier, Brier score against the majority label; LoRA, low-rank adaptation; LM, language model; NA, not applicable. C1, two structures; C2, hepatocystic triangle cleared; C3, cystic plate exposed. Temperature scaling and the abstention bands were fitted on validation only and applied unchanged to the test set; the released models are uncalibrated. A frame is called achieved when its probability is at or above the upper bound and not achieved when it is at or below the lower bound; between the bounds the model abstains. The band was chosen to maximise coverage (share of frames kept) with at most 5% selective error (share of kept frames whose call differs from the majority label) and a coverage of at least 0.5 on validation; “not met” marks a criterion for which no band reached that target. Flips per minute count changes of the binary call at the validation max-F1 threshold between consecutive labelled frames of a clip, per minute of clip time. For reference, a constant prediction at the validation prevalence has a test ECE of 0.014, 0.036 and 0.051, and a constant at the training mean of the confidence-weighted target scores 0.0376 on the official Brier metric. The encoders were fine-tuned on SAGES. ^‡^Released model evaluated with authors’ weights; PercEVA-CVS used 500 training and 200 selection clips (including our validation clips), while the exact EdgeCVS-5M training split is unverified; independence of its validation numbers and abstention band from original training cannot be verified.

**Supplementary Table S11:** **Inference cost per frame.** Time and memory from the decoded frame to the three probabilities, with test mAP for reference. *Source: Study analyses of the datasets and model outputs described in the Supplementary Methods.*

| **Model** | **Parameters (M)** | **GPU time (ms)** | **GPU memory (GiB)** | **CPU time (ms)** | **Test mAP** |
| --- | --- | --- | --- | --- | --- |
| *Vision-language decision models, no CVS training* | | | | | |
| Liquid d1-omni-600M, zero-shot | 587.1 | 25.0 | 1.24 | 1,997.4 | 0.156 |
| Clef 27B (4-bit), zero-shot | 27,360.0 | 441.4 | 18.42 | NA | 0.230 |
| JEV-27B-VL (4-bit), zero-shot | 27,780.0 | 1,217.7 | 21.11 | NA | 0.259 |
| *Vision-language decision models, adapted on SAGES* | | | | | |
| Clef-Flash 9B, LoRA LM + vision | 9,531.6 | 159.4 | 18.01 | NA | 0.638 |
| Liquid d1-3B, LoRA LM + vision | 3,123.5 | 65.2 | 5.95 | NA | 0.590 |
| *Control: vision tower of d1-3B without its language model* | | | | | |
| d1-3B vision tower + linear head (control) | 412.7 | 31.1 | NA^a^ | 2,619.5 | 0.542 |
| *CNN and hybrid encoders, fine-tuned on SAGES* | | | | | |
| ResNet-50 (ImageNet-1k) | 23.5 | 3.3 | 0.18 | 37.0 | 0.361 |
| SurgeNet-Cholec (CaFormer-S18) | 23.2 | 3.7 | 0.17 | 47.0 | 0.482 |
| *Vision-transformer encoders, fine-tuned on SAGES* | | | | | |
| EVA-02-B | 86.4 | 5.1 | 0.57 | 211.3 | 0.571 |
| EVA-02-L | 304.1 | 11.2 | 1.78 | 732.0 | 0.594 |
| *Released CVS models, authors’ weights* | | | | | |
| EdgeCVS-5M^‡^ | 5.3 | 3.3 | 0.07 | 20.2 | 0.665 |

Batch size 1 on real 1280 × 720 test frames; times are per frame, median of synchronised calls after warm-up in a principal benchmark session on an NVIDIA RTX 5090, with available GPU memory checked before timing but without continuous GPU-utilization telemetry; GPU memory is the peak allocated during these calls. Timings were based on 3–5 warm-up calls and 20–30 timed calls depending on model type; they do not quantify between-session variability or tail latency. Vision-language decision models were timed through their native decision call. LoRA models cost what their base model costs because the adapters can be merged into the base weights; parameters are those of the base model. The 27B rows come from their own 4-bit evaluation runs, not from the benchmark, and their parameter counts are those of the released checkpoints. CPU timing used 12 threads. Clef-Flash 9B ran with the reference causal-convolution implementation. Three later sessions on an otherwise idle GPU gave medians of 176 ms for Clef-Flash (174 ms with a prebuilt optimised kernel, 1.5% less), 12.3 ms for EVA-02-L, 3.3 ms for EdgeCVS-5M, 72 ms for d1-3B and 14.3 ms (1.88 GiB) for PercEVA-CVS in streaming use (main Results). ^a^The peak memory of the control is not interpretable because the benchmark loads the full model and removes the language-model layers afterwards. mAP, mean average precision over C1 to C3; LoRA, low-rank adaptation; LM, language model; NA, not applicable or not measured (the larger vision-language decision models were not timed on the CPU). ^‡^Released model evaluated with authors’ weights; PercEVA-CVS used 500 training and 200 selection clips (including our validation clips), while the exact EdgeCVS-5M training split is unverified.

**Supplementary Table S12:** **Planned and exploratory comparisons on the Endoscapes test split.** Paired differences (reference minus comparator) of models trained on SAGES and applied unchanged to the official Endoscapes test videos. *Source: Study analyses of the datasets and model outputs described in the Supplementary Methods.*

| **Id** | **Comparison** | **Difference in mAP (95% CI)** | **Difference in mean ROC-AUC (95% CI)** | **Reading** |
| --- | --- | --- | --- | --- |
| *Planned comparisons* | | | | |
| P1 | Liquid d1-3B LoRA LM + vision minus EVA-02-L, corrected runs (primary) | +0.0004 (−0.057 to +0.051) | +0.015 (−0.021 to +0.057) | no demonstrated difference |
| S1 | Liquid d1-3B LoRA LM + vision minus EdgeCVS-5M^‡^ | −0.194 (−0.243 to −0.134) | −0.087 (−0.123 to −0.051) | lower; EdgeCVS-5M is not external here (see notes) |
| S2 | Liquid d1-3B LoRA LM + vision minus Liquid d1-3B LoRA LM^†^, both with repeated augmentation | +0.083 (+0.038 to +0.138) | +0.039 (+0.014 to +0.068) | higher on Endoscapes, as on SAGES |
| S3 | Liquid d1-3B LoRA LM + vision minus EVA-02-B, corrected runs | +0.008 (−0.038 to +0.052) | +0.032 (−0.003 to +0.068) | no demonstrated difference |
| S4a | EVA-02-L with anatomy boxes minus EVA-02-L | +0.036 (−0.021 to +0.084) | +0.031 (−0.011 to +0.073) | no demonstrated difference |
| S4b | EVA-02-B with anatomy boxes minus EVA-02-B | +0.001 (−0.039 to +0.043) | +0.026 (−0.002 to +0.054) | no demonstrated difference |
| S5 | PercEVA-CVS^‡^ minus PercEVA stage 1^‡^ | +0.016 (−0.034 to +0.072) | +0.039 (+0.002 to +0.088) | no difference in mAP; higher in ROC-AUC |
| S6a | P1 on the repeated-augmentation runs | −0.007 (−0.054 to +0.043) | −0.001 (−0.032 to +0.029) | no demonstrated difference |
| S6b | Corrected minus repeated-augmentation run, Liquid d1-3B LoRA LM + vision | +0.009 (−0.010 to +0.027) | +0.008 (+0.001 to +0.014) | No demonstrated difference in mAP; higher observed ROC-AUC with corrected augmentation |
| S6c | Same, EVA-02-L | +0.001 (−0.029 to +0.039) | −0.009 (−0.032 to +0.011) | no demonstrated difference |
| S6d | Same, EVA-02-B | +0.006 (−0.020 to +0.041) | −0.009 (−0.036 to +0.015) | no demonstrated difference |
|  | Rank order by mAP of the five models of P1 and S1 to S3 | SAGES test: EdgeCVS-5M^‡^ 0.665, EVA-02-L 0.594, Liquid d1-3B LoRA LM + vision 0.590, EVA-02-B 0.571, Liquid d1-3B LoRA LM^†^ 0.466. Endoscapes test: EdgeCVS-5M^‡^ 0.753, Liquid d1-3B LoRA LM + vision 0.559, EVA-02-L 0.558, EVA-02-B 0.551, Liquid d1-3B LoRA LM^†^ 0.467. | | not preserved: EVA-02-L and Liquid d1-3B LoRA LM + vision change places |
| *Exploratory (not pre-specified), trained after the plan was fixed* | | | | |
|  | Clef-Flash 9B LoRA LM + vision minus EVA-02-L, corrected run | +0.076 (+0.026 to +0.114) | +0.056 (+0.016 to +0.105) | higher in mAP and ROC-AUC |
|  | Liquid d1-3B LoRA LM + vision minus d1-3B vision tower + linear head (control) | +0.047 (−0.009 to +0.092) | +0.028 (+0.006 to +0.046) | no demonstrated difference in mAP; higher in ROC-AUC |

mAP, mean average precision over C1 to C3; CI, confidence interval; ROC-AUC, area under the receiver operating characteristic curve; LoRA, low-rank adaptation; LM, language model. Official Endoscapes test split, 40 videos; intervals are 95% percentile intervals from 2,000 paired resamples of videos. The Endoscapes analysis plan was committed at 19:50 on 13 October 2026, after SAGES test results were available. Some Endoscapes predictions had been generated earlier that day (15:40–17:16), and the research log records an inspection at 19:59, but an earlier inspection cannot be excluded because there is no independent access log; the corrected primary-comparison models were trained after the plan was committed. No equivalence margin was fixed, so an interval that includes zero is no demonstrated difference, not equivalence. Corrected runs have the augmentation defect fixed; repeated-augmentation runs were trained before the fix. The order rule of the plan states that the order is preserved only if the five models of P1 and S1 to S3 have the same rank order by mAP as on the SAGES test set. EdgeCVS-5M is not an independent external comparator for Endoscapes because its authors report training on that dataset [1]. Its mAP is 0.942 on training videos, 0.948 on validation videos, and 0.753 on test videos; the exact video-level exposure of the released checkpoint is unverified. The readings of the exploratory rows use the same descriptive interpretation, but these comparisons were not specified in the original plan. For S2, the repeated-augmentation LM-only baseline was the lowest of three SAGES seeds; only that seed had Endoscapes predictions, so the cross-dataset direction should not be interpreted as a demonstrated transfer effect. ^†^Run with the repeated-augmentation defect for which no corrected run exists. ^‡^Released model evaluated with authors’ weights; PercEVA-CVS used 500 training and 200 selection clips (including our validation clips), while the exact EdgeCVS-5M training split is unverified.

**Supplementary Table S13:** **This study’s models beside the SAGES CVS Challenge 2024 entries.** Published entries in their published order with their published test mAP; the models of this study (italics) are placed by their test mAP on the same official test set. *Source: Study analyses of the datasets and model outputs described in the Supplementary Methods.*

| **Rank** | **Entry or model** | **Approach or regime** | **Test mAP** | **Source** |
| --- | --- | --- | --- | --- |
| 1 | Farm | several encoders (DINOv2, SigLIP and others) with LoRA, temporal network, seven-model ensemble, extra Endoscapes CVS labels | 0.691 | Challenge report |
| 2 | theator | EVA-02-L, six-model soup, causal temporal transformer | 0.689 | Challenge report |
| 3 | SDS-HD (DKFZ) | EVA-02-L, segmentation pseudo-labels, soft targets, five-fold ensemble | 0.688 | Challenge report |
|  | *EdgeCVS-5M^‡^* | *as released* | *0.665* | *This study, authors’ weights* |
|  | *PercEVA-CVS (15 s online)^‡^* | *as released* | *0.661* | *This study, authors’ weights* |
| 4 | mmll | ResNet-50 with object tokens, temporal transformer | 0.643 | Challenge report |
|  | *Clef-Flash 9B* | *LoRA LM + vision* | *0.638* | *This study* |
|  | *PercEVA stage 1 (EVA-02-L)^‡^* | *as released* | *0.631* | *This study, authors’ weights* |
| 5 | TUE-VCA | PVT-v2, surgical pretraining, pseudo-labels, five-model ensemble | 0.629 | Challenge report |
| 6 | Pandas | ConvNeXt V2, contrastive auxiliary loss | 0.615 | Challenge report |
|  | *EVA-02-L* | *fine-tuned* | *0.594* | *This study* |
|  | Organisers’ baseline (LG-DG) | latent graph with Endoscapes anatomy supervision | 0.5905 | Challenge report |
|  | *Liquid d1-3B* | *LoRA LM + vision* | *0.590* | *This study* |
|  | *EVA-02-B* | *fine-tuned* | *0.571* | *This study* |
|  | *Clef-Flash 9B^†^* | *LoRA LM* | *0.553* | *This study* |
| 7 | FightTumor | ConvNeXt-B, ImageNet | 0.548 | Challenge report |
|  | *d1-3B vision tower + linear head (control)* | *LoRA vision* | *0.542* | *This study* |
| 8 | Caresyntax | DenseNet-121, ImageNet, five-model ensemble | 0.533 | Challenge report |
| 9 | SRV-WEISS | EndoViT and CNNs with segmentation fusion | 0.489 | Challenge report |
|  | *SurgeNet-Cholec (CaFormer-S18)* | *fine-tuned* | *0.482* | *This study* |
| 10 | IRCV-URV | EfficientNet-B5, ImageNet, five-model ensemble | 0.470 | Challenge report |
|  | *Liquid d1-3B^†^* | *LoRA LM* | *0.466* | *This study* |
|  | *ResNet-50 (ImageNet-1k)* | *fine-tuned* | *0.361* | *This study* |
|  | *Liquid d1-3B* | *frozen probe* | *0.262* | *This study* |
|  | *JEV-27B-VL (4-bit)* | *zero-shot* | *0.259* | *This study* |
|  | *Clef 27B (4-bit)* | *zero-shot* | *0.230* | *This study* |
| 11 | Transformers |  | 0.200 | Challenge report |
|  | *Liquid d1-omni-600M* | *full fine-tune* | *0.190* | *This study* |
|  | *Clef-Flash 9B* | *zero-shot* | *0.186* | *This study* |
| 12 | CVS HUST |  | 0.160 | Challenge report |
|  | *Liquid d1-omni-600M* | *zero-shot* | *0.156* | *This study* |
|  | *Liquid d1-3B (fp32)* | *zero-shot* | *0.147* | *This study* |
| 13 | HFUT-MedIA |  | 0.143 | Challenge report |

mAP, mean average precision over C1 to C3; LoRA, low-rank adaptation; LM, language model. Challenge entries, approaches and test mAP as published in the challenge report (Alapatt et al., Table 3); the organisers’ baseline is unranked and the teams ranked 11 to 13 are named in the report (the third team’s name has a spelling variant across the report). Challenge entries were mostly ensembles built on the 700 labelled training clips, several with extra supervision, and the report gives no intervals. The models of this study are single models trained on 537 clips (released models: using their authors’ training and selection splits), so the table gives context, not a ranking. The top three entries lie within 0.003 of each other, while the 95% case-level interval of a single model here is about plus or minus 0.05. ^†^Run with the repeated-augmentation defect for which no corrected run exists. ^‡^Released model evaluated with authors’ weights; PercEVA-CVS used 500 training and 200 selection clips (including our validation clips), while the exact EdgeCVS-5M training split is unverified.

**Supplementary Table S14:** **Operating points per criterion at the validation max-F1 threshold.** Test-set discrimination and the calls made at the threshold that maximised F1 on validation, for the adapted vision-language decision models, the control, the vision-transformer encoders and the released CVS models. *Source: Study analyses of the datasets and model outputs described in the Supplementary Methods.*

| **Criterion** | **AP** | **ROC-AUC** | **Threshold** | **Sens.** | **Spec.** | **Prec.** | **F1** | **FPR** | **TP/FP/TN/FN** |
| --- | --- | --- | --- | --- | --- | --- | --- | --- | --- |
| *Liquid d1-3B^†^, LoRA LM* | | | | | | | | | |
| C1 | 0.418 | 0.840 | 0.42 | 0.397 | 0.943 | 0.458 | 0.425 | 0.057 | 233/276/4,537/354 |
| C2 | 0.661 | 0.857 | 0.34 | 0.714 | 0.831 | 0.567 | 0.632 | 0.169 | 914/698/3,422/366 |
| C3 | 0.318 | 0.816 | 0.31 | 0.633 | 0.823 | 0.294 | 0.402 | 0.177 | 356/855/3,983/206 |
| *Clef-Flash 9B^†^, LoRA LM* | | | | | | | | | |
| C1 | 0.445 | 0.843 | 0.24 | 0.521 | 0.901 | 0.392 | 0.447 | 0.099 | 306/475/4,338/281 |
| C2 | 0.726 | 0.887 | 0.27 | 0.726 | 0.858 | 0.613 | 0.665 | 0.142 | 929/587/3,533/351 |
| C3 | 0.488 | 0.881 | 0.30 | 0.612 | 0.900 | 0.416 | 0.496 | 0.100 | 344/482/4,356/218 |
| *Liquid d1-3B, LoRA LM + vision* | | | | | | | | | |
| C1 | 0.485 | 0.864 | 0.25 | 0.642 | 0.884 | 0.403 | 0.495 | 0.116 | 377/558/4,255/210 |
| C2 | 0.771 | 0.904 | 0.27 | 0.798 | 0.845 | 0.616 | 0.695 | 0.155 | 1,021/637/3,483/259 |
| C3 | 0.514 | 0.884 | 0.38 | 0.591 | 0.920 | 0.461 | 0.518 | 0.080 | 332/388/4,450/230 |
| *Clef-Flash 9B, LoRA LM + vision* | | | | | | | | | |
| C1 | 0.516 | 0.874 | 0.29 | 0.596 | 0.906 | 0.437 | 0.504 | 0.094 | 350/451/4,362/237 |
| C2 | 0.799 | 0.914 | 0.28 | 0.804 | 0.861 | 0.643 | 0.715 | 0.139 | 1,029/571/3,549/251 |
| C3 | 0.599 | 0.909 | 0.36 | 0.689 | 0.916 | 0.488 | 0.571 | 0.084 | 387/406/4,432/175 |
| *d1-3B vision tower + linear head (control), LoRA vision* | | | | | | | | | |
| C1 | 0.431 | 0.838 | 0.19 | 0.571 | 0.884 | 0.375 | 0.453 | 0.116 | 335/558/4,255/252 |
| C2 | 0.758 | 0.894 | 0.21 | 0.800 | 0.842 | 0.611 | 0.693 | 0.158 | 1,024/651/3,469/256 |
| C3 | 0.437 | 0.856 | 0.21 | 0.721 | 0.830 | 0.330 | 0.453 | 0.170 | 405/822/4,016/157 |
| *EVA-02-B, fine-tuned* | | | | | | | | | |
| C1 | 0.444 | 0.829 | 0.30 | 0.528 | 0.913 | 0.425 | 0.471 | 0.087 | 310/420/4,393/277 |
| C2 | 0.736 | 0.880 | 0.31 | 0.718 | 0.898 | 0.685 | 0.701 | 0.102 | 919/422/3,698/361 |
| C3 | 0.532 | 0.859 | 0.32 | 0.578 | 0.924 | 0.469 | 0.518 | 0.076 | 325/368/4,470/237 |
| *EVA-02-L, fine-tuned* | | | | | | | | | |
| C1 | 0.456 | 0.845 | 0.48 | 0.450 | 0.939 | 0.474 | 0.462 | 0.061 | 264/293/4,520/323 |
| C2 | 0.793 | 0.908 | 0.66 | 0.659 | 0.927 | 0.738 | 0.697 | 0.073 | 844/299/3,821/436 |
| C3 | 0.532 | 0.874 | 0.37 | 0.651 | 0.895 | 0.419 | 0.510 | 0.105 | 366/507/4,331/196 |
| *PercEVA-CVS (15 s online)^‡^, as released* | | | | | | | | | |
| C1 | 0.527 | 0.890 | 0.89 | 0.354 | 0.972 | 0.603 | 0.446 | 0.028 | 208/137/4,676/379 |
| C2 | 0.823 | 0.923 | 0.73 | 0.731 | 0.926 | 0.754 | 0.742 | 0.074 | 936/306/3,814/344 |
| C3 | 0.634 | 0.923 | 0.82 | 0.653 | 0.944 | 0.575 | 0.612 | 0.056 | 367/271/4,567/195 |
| *EdgeCVS-5M^‡^, as released* | | | | | | | | | |
| C1 | 0.556 | 0.882 | 0.45 | 0.520 | 0.936 | 0.498 | 0.509 | 0.064 | 305/307/4,506/282 |
| C2 | 0.818 | 0.922 | 0.41 | 0.735 | 0.915 | 0.728 | 0.731 | 0.085 | 941/352/3,768/339 |
| C3 | 0.620 | 0.924 | 0.43 | 0.642 | 0.947 | 0.586 | 0.613 | 0.053 | 361/255/4,583/201 |

Thresholds were chosen on validation (maximum F1) and applied unchanged to the test set; for PercEVA-CVS the validation clips overlapped its original training or model-selection partitions, limiting independence of threshold selection. For EdgeCVS-5M, overlap with the original training split could not be verified. Counts are over the 5,400 test frames, against the majority label. AP, average precision; ROC-AUC, area under the receiver operating characteristic curve; F1, harmonic mean of precision and sensitivity; Sens., sensitivity; Spec., specificity; Prec., precision (PPV, positive predictive value); FPR, false-positive rate; TP, FP, true and false positives; TN, FN, true and false negatives; LoRA, low-rank adaptation; LM, language model. C1, two structures; C2, hepatocystic triangle cleared; C3, cystic plate exposed. ^†^Run with the repeated-augmentation defect for which no corrected run exists. ^‡^Released model evaluated with authors’ weights; PercEVA-CVS used 500 training and 200 selection clips (including our validation clips), while the exact EdgeCVS-5M training split is unverified; independence of its validation numbers from original training cannot be verified.

**Supplementary Table S15:** **Clip-level performance and intervals over countries.** Part A scores each test clip once; part B repeats the interval estimates of the frame-level test mAP with the anonymised country code, instead of the case, as the resampling unit. *Source: Study analyses of the datasets and model outputs described in the Supplementary Methods.*

*A. Clip level (300 test clips)*

|  |  | **Highest frame probability** | | **Mean frame probability** |
| --- | --- | --- | --- | --- |
| **Model** | **Regime** | **mAP (95% CI)** | **AP C1 / C2 / C3** | **mAP (95% CI)** |
| Chance (share of clips) | NA | 0.414 | 0.377 / 0.560 / 0.307 | 0.414 |
| *Vision-language decision models, adapted on SAGES* | | | | |
| Liquid d1-3B | LoRA LM + vision | 0.805 (0.751–0.853) | 0.745 / 0.899 / 0.771 | 0.771 (0.713–0.828) |
| Clef-Flash 9B | LoRA LM + vision | 0.813 (0.758–0.859) | 0.750 / 0.913 / 0.774 | 0.795 (0.741–0.847) |
| *Control: vision tower of d1-3B without its language model* | | | | |
| d1-3B vision tower + linear head (control) | LoRA vision | 0.773 (0.718–0.827) | 0.697 / 0.877 / 0.744 | 0.758 (0.702–0.818) |
| *Vision-transformer encoders, fine-tuned on SAGES* | | | | |
| EVA-02-B | fine-tuned | 0.774 (0.714–0.828) | 0.724 / 0.859 / 0.739 | 0.785 (0.727–0.838) |
| EVA-02-L | fine-tuned | 0.789 (0.733–0.839) | 0.749 / 0.894 / 0.722 | 0.775 (0.718–0.831) |
| *Released CVS models, authors’ weights* | | | | |
| PercEVA-CVS (15 s online)^‡^ | as released | 0.827 (0.782–0.869) | 0.753 / 0.908 / 0.821 | 0.759 (0.708–0.812) |
| EdgeCVS-5M^‡^ | as released | 0.833 (0.785–0.878) | 0.797 / 0.920 / 0.784 | 0.813 (0.760–0.861) |

*B. Intervals over cases and over country codes (18 country codes)*

| **Quantity** | **Estimate** | **Interval over cases** | **Interval over country codes** |
| --- | --- | --- | --- |
| *Test mAP* | | | |
| Liquid d1-3B, LoRA LM + vision | 0.590 | (0.534–0.642) | (0.510–0.639) |
| Clef-Flash 9B, LoRA LM + vision | 0.638 | (0.583–0.687) | (0.545–0.691) |
| d1-3B vision tower + linear head (control), LoRA vision | 0.542 | (0.492–0.591) | (0.464–0.606) |
| EVA-02-B, fine-tuned | 0.571 | (0.510–0.623) | (0.461–0.616) |
| EVA-02-L, fine-tuned | 0.594 | (0.534–0.647) | (0.468–0.653) |
| PercEVA-CVS (15 s online)^‡^, as released | 0.661 | (0.603–0.709) | (0.548–0.708) |
| EdgeCVS-5M^‡^, as released | 0.665 | (0.611–0.712) | (0.560–0.709) |
| *Paired difference in test mAP* | | | |
| Liquid d1-3B LoRA LM + vision minus EVA-02-L | −0.004 | (−0.033 to +0.028) | (−0.028 to +0.052) |
| Liquid d1-3B LoRA LM + vision minus EVA-02-B | +0.019 | (−0.010 to +0.051) | (−0.002 to +0.057) |
| Liquid d1-3B LoRA LM + vision minus EdgeCVS-5M^‡^ | −0.075 | (−0.107 to −0.040) | (−0.098 to −0.039) |

AP, average precision; mAP, mean AP over C1 to C3; CI, confidence interval; LoRA, low-rank adaptation; LM, language model; NA, not applicable. Part A: each clip is scored by its highest or its mean frame probability against the clip-level label, the majority of the three raters’ video-level votes; the chance row is the share of clips with each criterion, which is the AP of a constant score whichever frame summary is used. Part B: country resampling treats the anonymised country codes of the test split as the resampling unit. Intervals are 95% percentile intervals from 1,000 case-level resamples (part A) and from 1,000 resamples of cases or country codes for test mAP and 2,000 paired resamples for differences (part B). ^‡^Released model evaluated with authors’ weights; PercEVA-CVS used 500 training and 200 selection clips (including our validation clips), while the exact EdgeCVS-5M training split is unverified; independence of its validation numbers from original training cannot be verified.

**Supplementary Table S16:** **Additional runs and sensitivity analyses.** Test mAP of runs not shown in the main results table: frozen encoders, zero-shot variants, seed repeats, runs with the repeated-augmentation defect and test-clip subsets. *Source: Study analyses of the datasets and model outputs described in the Supplementary Methods.*

| **Group** | **Model or variant** | **Test mAP (95% CI)** |
| --- | --- | --- |
| Frozen encoder + head | ResNet-50 (ImageNet-1k) | 0.296 (0.249–0.348) |
|  | V-JEPA 2 ViT-L | 0.317 (0.267–0.373) |
|  | SurgeNetXL (CaFormer-S18) | 0.321 (0.272–0.378) |
|  | SurgeNet-Cholec (CaFormer-S18) | 0.354 (0.300–0.411) |
|  | EVA-02-B | 0.374 (0.323–0.423) |
|  | EdgeCVS backbone^‡^ | 0.631 (0.575–0.680) |
| Zero-shot d1-3B variants | Liquid d1-3B, bf16 | 0.148 (0.122–0.180) |
|  | Liquid d1-3B, fp32, short question | 0.140 (0.118–0.168) |
|  | Liquid d1-3B, fp32, four-frame state | 0.140 (0.115–0.172) |
| Seed repeats, corrected runs | Liquid d1-3B, LoRA LM + vision, seed 20261011 | 0.590 (0.534–0.642) |
|  | Liquid d1-3B, LoRA LM + vision, seed 1 | 0.607 (0.546–0.657) |
|  | Liquid d1-3B, LoRA LM + vision, seed 2 | 0.602 (0.545–0.655) |
|  | Liquid d1-3B, LoRA LM + vision, mean (SD) of 3 seeds | 0.600 (SD 0.009) |
|  | EVA-02-L, fine-tuned, seed 20261011 | 0.594 (0.534–0.647) |
|  | EVA-02-L, fine-tuned, seed 1 | 0.594 (0.537–0.648) |
|  | EVA-02-L, fine-tuned, seed 2 | 0.589 (0.535–0.638) |
|  | EVA-02-L, fine-tuned, mean (SD) of 3 seeds | 0.592 (SD 0.003) |
|  | EVA-02-B, fine-tuned, seed 20261011 | 0.571 (0.510–0.623) |
|  | EVA-02-B, fine-tuned, seed 1 | 0.572 (0.516–0.624) |
|  | EVA-02-B, fine-tuned, seed 2 | 0.513 (0.463–0.565) |
|  | EVA-02-B, fine-tuned, mean (SD) of 3 seeds | 0.552 (SD 0.034) |
|  | Clef-Flash 9B, LoRA LM + vision, seed 20261011 | 0.638 (0.583–0.687) |
|  | Clef-Flash 9B, LoRA LM + vision, seed 1^r^ | 0.629 (0.569–0.681) |
|  | Clef-Flash 9B, LoRA LM + vision, seed 2^r^ | 0.631 (0.573–0.682) |
|  | Clef-Flash 9B, LoRA LM + vision, mean (SD) of 3 seeds | 0.633 (SD 0.005) |
|  | Clef-Flash 9B, LoRA LM only^r^ | 0.560 (0.501–0.616) |
| Repeated-augmentation runs | Liquid d1-3B, LoRA LM + vision^†^ | 0.584 (0.527–0.636) |
|  | Liquid d1-3B, LoRA LM + vision, four epochs^†^ | 0.571 (0.512–0.622) |
|  | Liquid d1-3B, LoRA LM, seed 20261011^†^ | 0.466 (0.409–0.519) |
|  | Liquid d1-3B, LoRA LM, seed 1^†^ | 0.492 (0.430–0.549) |
|  | Liquid d1-3B, LoRA LM, seed 2^†^ | 0.495 (0.436–0.547) |
|  | ResNet-50 (ImageNet-1k), fine-tuned^†^ | 0.295 (0.248–0.344) |
|  | SurgeNet-Cholec (CaFormer-S18), fine-tuned^†^ | 0.485 (0.429–0.537) |
|  | EVA-02-B, fine-tuned, seed 20261011^†^ | 0.547 (0.485–0.601) |
|  | EVA-02-B, fine-tuned, seed 1^†^ | 0.560 (0.492–0.623) |
|  | EVA-02-B, fine-tuned, seed 2^†^ | 0.541 (0.489–0.594) |
|  | EVA-02-L, fine-tuned^†^ | 0.601 (0.539–0.657) |
| 274 test clips without a copy | Clef-Flash 9B, LoRA LM + vision | 0.635 |
|  | Liquid d1-3B, LoRA LM + vision | 0.585 |
|  | EVA-02-L, fine-tuned | 0.587 |
|  | EdgeCVS-5M^‡^ | 0.663 |
| 26 test clips with a copy | Clef-Flash 9B, LoRA LM + vision | 0.667 |
|  | Liquid d1-3B, LoRA LM + vision | 0.643 |
|  | EVA-02-L, fine-tuned | 0.682 |
|  | EdgeCVS-5M^‡^ | 0.786 |

mAP, mean average precision over C1 to C3; CI, confidence interval; LoRA, low-rank adaptation; LM, language model; SD, standard deviation over seeds; bf16 and fp32, 16-bit brain floating-point and 32-bit floating-point weights. Intervals are 95% percentile intervals from 1,000 case-level bootstrap resamples. Frozen-backbone runs and zero-shot variants are unaffected by the augmentation defect. Seed 20261011 is the seed of every trained run in the main results table. ^r^Run added after review (not used for any model choice). Test-clip subsets split the official test set by whether a clip has a copy of its footage in the official training split; no interval was saved for the subsets. ^†^Run with the repeated-augmentation defect; the corrected runs are in the main results table, except for the d1-3B LoRA LM runs, for which no corrected run exists. ^‡^Released model evaluated with authors’ weights; PercEVA-CVS used 500 training and 200 selection clips (including our validation clips), while the exact EdgeCVS-5M training split is unverified; independence of its validation numbers from original training cannot be verified.

**Supplementary Table S17:** **Ablations.** Effect of temporal context, training target, anatomy supervision and the language model on test mAP. *Source: Study ablation experiments on SAGES CVS 2024 and auxiliary Endoscapes anatomy annotations, as specified in the table notes.*

| **Setting** | **Test mAP or difference (95% CI)** | **Observations** |
| --- | --- | --- |
| *Temporal context* | | |
| Causal transformer, 1 s | 0.476 (0.423–0.529) | No gain beyond uncertainty intervals. Decision flips decrease from 1.8 to 1.3 per minute. |
| Causal transformer, 4 s | 0.484 (0.431–0.536) |  |
| Causal transformer, 8 s | 0.484 (0.429–0.536) |  |
| Causal transformer, 16 s | 0.486 (0.431–0.541) |  |
| Mean pooling, 1 s | 0.449 (0.399–0.500) |  |
| Mean pooling, 4 s | 0.437 (0.388–0.486) |  |
| Mean pooling, 8 s | 0.427 (0.377–0.476) |  |
| Mean pooling, 16 s | 0.407 (0.354–0.458) |  |
| *Four-frame state* | | |
| d1-3B LoRA LM, one frame^†^ | 0.466 (0.409–0.519) | No change. |
| d1-3B LoRA LM, four-frame | 0.466 (0.412–0.519) |  |
| Four vs one frame | 0.0000 (−0.019 to +0.018) |  |
| *Training target* | | |
| Majority^†^ (Brier 0.062) | 0.485 (0.429–0.537) | mAP unchanged. Calibration improves (best raw official Brier: 0.032). |
| Soft^†^ (Brier 0.054) | 0.483 (0.433–0.536) |  |
| Confidence-aware^†^ (Brier 0.032) | 0.463 (0.412–0.517) |  |
| Majority, class weights^†^ (Brier 0.097) | 0.476 (0.424–0.531) |  |
| *Anatomy boxes, auxiliary loss* | | |
| EVA-02-L + boxes minus EVA-02-L | +0.006 (−0.026 to +0.041) | No measurable gain; boxes from another centre (1,212 frames). |
| EVA-02-B + boxes minus EVA-02-B | −0.010 (−0.034 to +0.018) |  |
| *Language-model stack (d1-3B)* | | |
| Vision tower alone (control) | 0.542 (0.492–0.591) | About five points above a linear read-out of the same tower; does not isolate language reasoning. |
| d1-3B LoRA LM + vision minus control | +0.048 (+0.019 to +0.074) |  |
| *Vision-encoder adaptation (Clef-Flash, augmentation-matched)* | | |
| Clef-Flash LoRA LM only | 0.560 (0.501–0.616) | Language-only adaptation stays below EVA-02-L (−0.034, −0.066 to −0.0004). |
| LoRA LM + vision minus LM only | +0.078 (+0.053 to +0.103) | Further seeds: +0.069 and +0.071. |

mAP, mean average precision over C1 to C3; CI, confidence interval; LoRA, low-rank adaptation; LM, language model. All rows are exploratory except the vision-tower control, whose reading rule was fixed before its result was known. The augmentation-matched Clef-Flash language-model-only run was added after review. Temporal heads are a causal transformer or mean pooling over the last 1 to 16 one-per-second frames, trained on frozen embeddings of the original fine-tuned SurgeNet-Cholec run (the run with the repeated-augmentation defect). Training-target rows are fine-tuned SurgeNet-Cholec runs; Brier is the official Brier score of the raw (uncalibrated) outputs. Anatomy rows add an auxiliary box-localisation loss from Endoscapes to fine-tuned EVA-02 and are compared with the corrected EVA-02 runs. Single-model intervals are 95% percentile intervals from 1,000 case-level bootstrap resamples; paired differences use 2,000 paired case resamples. ^†^Run with the repeated-augmentation defect for which no corrected run exists.

**Supplementary Table S18:** **Complete CVS at four validation-chosen operating points.** SAGES test set; two per-criterion and two composite-score operating points. *Source: Study analyses of the SAGES CVS Challenge 2024 test set and model outputs described in the Supplementary Methods.*

| **Model** | **Operating point** | **Called** | **TP** | **FP** | **Sens.** | **Spec.** | **PPV** | **Clips with FP** |
| --- | --- | --- | --- | --- | --- | --- | --- | --- |
| *Vision-language decision models, adapted on SAGES* | | | | | | | | |
| Clef-Flash 9B, LoRA LM + vision | Criterion max-F1 | 429 | 122 | 307 | 0.663 | 0.941 | 0.284 | 92 |
|  | Criterion spec. ≥ 0.95 | 293 | 96 | 197 | 0.522 | 0.962 | 0.328 | 65 |
|  | Composite max-F1 | 224 | 89 | 135 | 0.484 | 0.974 | 0.397 | 46 |
|  | Composite spec. ≥ 0.99 | 169 | 72 | 97 | 0.391 | 0.981 | 0.426 | 38 |
| Liquid d1-3B, LoRA LM + vision | Criterion max-F1 | 458 | 115 | 343 | 0.625 | 0.934 | 0.251 | 98 |
|  | Criterion spec. ≥ 0.95 | 304 | 96 | 208 | 0.522 | 0.960 | 0.316 | 62 |
|  | Composite max-F1 | 349 | 105 | 244 | 0.571 | 0.953 | 0.301 | 68 |
|  | Composite spec. ≥ 0.99 | 164 | 57 | 107 | 0.310 | 0.979 | 0.348 | 36 |
| *Vision-transformer encoders, fine-tuned on SAGES* | | | | | | | | |
| EVA-02-L | Criterion max-F1 | 317 | 86 | 231 | 0.467 | 0.956 | 0.271 | 67 |
|  | Criterion spec. ≥ 0.95 | 233 | 74 | 159 | 0.402 | 0.970 | 0.318 | 54 |
|  | Composite max-F1 | 241 | 77 | 164 | 0.418 | 0.969 | 0.320 | 49 |
|  | Composite spec. ≥ 0.99 | 143 | 52 | 91 | 0.283 | 0.983 | 0.364 | 36 |
| EVA-02-B | Criterion max-F1 | 376 | 99 | 277 | 0.538 | 0.947 | 0.263 | 87 |
|  | Criterion spec. ≥ 0.95 | 275 | 74 | 201 | 0.402 | 0.961 | 0.269 | 70 |
|  | Composite max-F1 | 292 | 82 | 210 | 0.446 | 0.960 | 0.281 | 71 |
|  | Composite spec. ≥ 0.99 | 167 | 53 | 114 | 0.288 | 0.978 | 0.317 | 40 |
| *Released CVS models, authors’ weights* | | | | | | | | |
| EdgeCVS-5M^‡^ | Criterion max-F1 | 284 | 95 | 189 | 0.516 | 0.964 | 0.335 | 61 |
|  | Criterion spec. ≥ 0.95 | 341 | 104 | 237 | 0.565 | 0.955 | 0.305 | 75 |
|  | Composite max-F1 | 156 | 65 | 91 | 0.353 | 0.983 | 0.417 | 35 |
|  | Composite spec. ≥ 0.99 | 175 | 67 | 108 | 0.364 | 0.979 | 0.383 | 38 |
| PercEVA stage 1 (EVA-02-L)^‡^ | Criterion max-F1 | 183 | 73 | 110 | 0.397 | 0.979 | 0.399 | 38 |
|  | Criterion spec. ≥ 0.95 | 301 | 94 | 207 | 0.511 | 0.960 | 0.312 | 68 |
|  | Composite max-F1 | 142 | 58 | 84 | 0.315 | 0.984 | 0.408 | 31 |
|  | Composite spec. ≥ 0.99 | 143 | 58 | 85 | 0.315 | 0.984 | 0.406 | 32 |
| PercEVA-CVS (15 s online)^‡^ | Criterion max-F1 | 207 | 81 | 126 | 0.440 | 0.976 | 0.391 | 41 |
|  | Criterion spec. ≥ 0.95 | 298 | 103 | 195 | 0.560 | 0.963 | 0.346 | 57 |
|  | Composite max-F1 | 126 | 54 | 72 | 0.293 | 0.986 | 0.429 | 22 |
|  | Composite spec. ≥ 0.99 | 155 | 58 | 97 | 0.315 | 0.981 | 0.374 | 32 |

Per-criterion max-F1 and spec. ≥ 0.95: every criterion above its own validation threshold (maximizing F1, or giving validation specificity ≥ 0.95 for that criterion). Composite: the product of the three calibrated probabilities above the validation threshold that maximizes complete-CVS F1, or the lowest giving complete-CVS specificity ≥ 0.99. Clips with FP, of 300 test clips. Sens., sensitivity; spec., specificity; PPV, positive predictive value. ^‡^Released model evaluated with authors’ weights; its validation-chosen thresholds were selected on clips that overlap its documented (PercEVA) or unverified (EdgeCVS-5M) development data.

**Supplementary Table S19:** **Discrimination of complete CVS.** Average precision of the composite score (product of the three calibrated criterion probabilities) for complete CVS on the SAGES test set, and paired differences. *Source: Study analyses of the SAGES CVS Challenge 2024 test set and model outputs described in the Supplementary Methods.*

| **Reference** | **Comparator** | **AP ref.** | **AP comp.** | **Difference (95% CI)** |
| --- | --- | --- | --- | --- |
| Clef-Flash 9B, LoRA LM + vision | Liquid d1-3B, LoRA LM + vision | 0.376 | 0.322 | +0.054 (−0.028 to +0.151) |
| Clef-Flash 9B, LoRA LM + vision | EVA-02-L | 0.376 | 0.308 | +0.068 (−0.020 to +0.170) |
| Clef-Flash 9B, LoRA LM + vision | EVA-02-B | 0.376 | 0.277 | +0.099 (+0.009 to +0.191) |
| Clef-Flash 9B, LoRA LM + vision | EdgeCVS-5M^‡^ | 0.376 | 0.320 | +0.056 (−0.066 to +0.157) |
| Clef-Flash 9B, LoRA LM + vision | PercEVA stage 1 (EVA-02-L)^‡^ | 0.376 | 0.339 | +0.037 (−0.084 to +0.140) |
| Clef-Flash 9B, LoRA LM + vision | PercEVA-CVS (15 s online)^‡^ | 0.376 | 0.345 | +0.030 (−0.096 to +0.140) |
| Liquid d1-3B, LoRA LM + vision | EVA-02-L | 0.322 | 0.308 | +0.014 (−0.078 to +0.096) |
| Liquid d1-3B, LoRA LM + vision | EVA-02-B | 0.322 | 0.277 | +0.045 (−0.023 to +0.123) |
| Liquid d1-3B, LoRA LM + vision | EdgeCVS-5M^‡^ | 0.322 | 0.320 | +0.002 (−0.135 to +0.093) |
| Liquid d1-3B, LoRA LM + vision | PercEVA stage 1 (EVA-02-L)^‡^ | 0.322 | 0.339 | −0.016 (−0.135 to +0.083) |
| Liquid d1-3B, LoRA LM + vision | PercEVA-CVS (15 s online)^‡^ | 0.322 | 0.345 | −0.023 (−0.141 to +0.078) |

AP, average precision; the AP of a constant score equals the prevalence, 0.034. Intervals: 1,000 paired case-group bootstrap resamples with identical draws for both models; unadjusted for multiple comparisons. ^‡^Released model evaluated with authors’ weights; its validation-chosen thresholds were selected on clips that overlap its documented (PercEVA) or unverified (EdgeCVS-5M) development data.

**Supplementary Table S20:** **Complete-CVS calls by rater agreement.** Percentage of SAGES test frames called complete CVS, by the number of the three raters whose own votes for C1, C2 and C3 were all positive. *Source: Study analyses of the SAGES CVS Challenge 2024 test set and model outputs described in the Supplementary Methods.*

|  |  | **Raters calling complete CVS** | | | |
| --- | --- | --- | --- | --- | --- |
| **Model** | **Operating point** | **0 of 3 (4,842)** | **1 of 3 (405)** | **2 of 3 (101)** | **3 of 3 (52)** |
| *Vision-language decision models, adapted on SAGES* | | | | | |
| Clef-Flash 9B, LoRA LM + vision | Criterion max-F1 | 3.3 | 41.5 | 61.4 | 78.8 |
|  | Composite spec. ≥ 0.99 | 0.8 | 18.0 | 32.7 | 50.0 |
| Liquid d1-3B, LoRA LM + vision | Criterion max-F1 | 4.0 | 40.2 | 61.4 | 75.0 |
|  | Composite spec. ≥ 0.99 | 0.9 | 17.8 | 24.8 | 44.2 |
| *Vision-transformer encoders, fine-tuned on SAGES* | | | | | |
| EVA-02-L | Criterion max-F1 | 2.3 | 33.1 | 42.6 | 53.8 |
|  | Composite spec. ≥ 0.99 | 0.8 | 14.8 | 24.8 | 40.4 |
| EVA-02-B | Criterion max-F1 | 3.1 | 35.6 | 48.5 | 67.3 |
|  | Composite spec. ≥ 0.99 | 1.0 | 17.5 | 25.7 | 42.3 |
| *Released CVS models, authors’ weights* | | | | | |
| EdgeCVS-5M^‡^ | Criterion max-F1 | 1.7 | 29.6 | 48.5 | 63.5 |
|  | Composite spec. ≥ 0.99 | 0.7 | 19.5 | 33.7 | 51.9 |
| PercEVA stage 1 (EVA-02-L)^‡^ | Criterion max-F1 | 0.9 | 19.3 | 35.6 | 48.1 |
|  | Composite spec. ≥ 0.99 | 0.7 | 14.8 | 26.7 | 40.4 |
| PercEVA-CVS (15 s online)^‡^ | Criterion max-F1 | 1.2 | 20.2 | 39.6 | 51.9 |
|  | Composite spec. ≥ 0.99 | 0.8 | 16.3 | 22.8 | 48.1 |

Numbers of frames in parentheses. Frames with 2 or 3 of 3 raters are the unanimous or near-unanimous complete-CVS frames; a frame can be complete CVS by the per-criterion majority without any single rater marking all three criteria, so these strata do not sum to the 184 reference-positive frames. Operating points as in main-text Table 2. ^‡^Released model evaluated with authors’ weights; its validation-chosen thresholds were selected on clips that overlap its documented (PercEVA) or unverified (EdgeCVS-5M) development data.

**Supplementary Table S21:** **Sequence of SAGES test evaluations.** All 61 full test evaluations (5,400 frames) and 3 partial or smoke evaluations, in the order their predictions were written, with the protocol events between them. *Source: Study analyses of the SAGES CVS Challenge 2024 test set and model outputs described in the Supplementary Methods.*

| **#** | **Written** | **Run** | **Val mAP** | **Test mAP** | **Best before** |
| --- | --- | --- | --- | --- | --- |
| 1 | 2026-10-11 13:20 | edgecvs_5m_pretrained | 0.861 | 0.665 |  |
| 2 | 2026-10-11 13:22 | enc_resnet50_frozen | 0.300 | 0.296 |  |
| 3 | 2026-10-11 13:36 | enc_surgenet_cholec_frozen | 0.326 | 0.354 | 0.296 |
| 4 | 2026-10-11 13:37 | enc_surgenet_xl_frozen | 0.355 | 0.321 | 0.354 |
| 5 | 2026-10-11 13:40 | enc_eva02_base_frozen | 0.399 | 0.374 | 0.354 |
| 6 | 2026-10-11 13:43 | enc_vjepa2_frozen | 0.341 | 0.317 | 0.374 |
| 7 | 2026-10-11 13:44 | enc_edgecvs_backbone_frozen | 0.787 | 0.631 | 0.374 |
| 8 | 2026-10-11 13:53 | perceva_cvs_pretrained | 0.861 | 0.661 | 0.631 |
| 9 | 2026-10-11 13:53 | perceva_eva02L_frame_pretrained | 0.862 | 0.631 | 0.631 |
| 10 | 2026-10-11 14:12 | zs_liquid_d1_3b_bfloat16_full | 0.168 | 0.148 | 0.631 |
| 11 | 2026-10-11 14:18 | enc_surgenet_cholec_ft | 0.478 | 0.485 | 0.631 |
| 12 | 2026-10-11 14:26 | zs_liquid_d1_3b_float32_full | 0.175 | 0.147 | 0.631 |
| 13 | 2026-10-11 14:30 | enc_resnet50_ft | 0.316 | 0.295 | 0.631 |
| 14 | 2026-10-11 14:34 | zs_liquid_d1_omni_float16_full | 0.165 | 0.156 | 0.631 |
| 15 | 2026-10-11 14:41 | enc_eva02_base_ft | 0.588 | 0.547 | 0.631 |
| 16 | 2026-10-11 14:48 | enc_surgenet_cholec_ft_soft | 0.472 | 0.483 | 0.631 |
| 17 | 2026-10-11 14:54 | enc_surgenet_cholec_ft_posw | 0.468 | 0.476 | 0.631 |
| 18 | 2026-10-11 15:00 | enc_surgenet_cholec_ft_ca | 0.448 | 0.463 | 0.631 |
| 19 | 2026-10-11 15:12 | s1_d1_3b_probe | 0.332 | 0.262 | 0.631 |
| 20 | 2026-10-11 15:12 | temp_enc_surgenet_cholec_ft_causal_tf_w1 | 0.472 | 0.476 | 0.631 |
| 21 | 2026-10-11 15:12 | temp_enc_surgenet_cholec_ft_causal_tf_w16 | 0.483 | 0.486 | 0.631 |
| 22 | 2026-10-11 15:12 | temp_enc_surgenet_cholec_ft_causal_tf_w4 | 0.477 | 0.484 | 0.631 |
| 23 | 2026-10-11 15:12 | temp_enc_surgenet_cholec_ft_causal_tf_w8 | 0.477 | 0.484 | 0.631 |
| 24 | 2026-10-11 15:16 | temp_enc_surgenet_cholec_ft_mean_w1 | 0.485 | 0.449 | 0.631 |
| 25 | 2026-10-11 15:16 | temp_enc_surgenet_cholec_ft_mean_w16 | 0.420 | 0.407 | 0.631 |
| 26 | 2026-10-11 15:16 | temp_enc_surgenet_cholec_ft_mean_w4 | 0.468 | 0.437 | 0.631 |
| 27 | 2026-10-11 15:16 | temp_enc_surgenet_cholec_ft_mean_w8 | 0.449 | 0.427 | 0.631 |
| 28 | 2026-10-11 16:18 | enc_eva02_large_ft | 0.617 | 0.601 | 0.631 |
| 29 | 2026-10-11 16:34 | enc_eva02_base_ft_s1 | 0.572 | 0.560 | 0.631 |
| 30 | 2026-10-11 16:50 | enc_eva02_base_ft_s2 | 0.571 | 0.541 | 0.631 |
| 31 | 2026-10-11 17:29 | s1_d1_3b_lora | 0.540 | 0.466 | 0.631 |
| 32 | 2026-10-11 18:14 | zs_liquid_d1_3b_float32_short | 0.168 | 0.140 | 0.631 |
| 33 | 2026-10-11 19:12 | zs_liquid_d1_3b_float32_full_ctx4 | 0.181 | 0.140 | 0.631 |
| 34 | 2026-10-11 20:02 | s1_d1_3b_lora_vis | 0.606 | 0.584 | 0.631 |
| 35 | 2026-10-11 21:45 | s1_d1_3b_lora_ctx4 | 0.549 | 0.466 | 0.631 |
| 36 | 2026-10-11 21:58 | s1_d1_3b_lora_s1 | 0.554 | 0.492 | 0.631 |
| 37 | 2026-10-11 22:19 | zs_clef_flash_bfloat16_full | 0.191 | 0.186 | 0.631 |
| 38 | 2026-10-11 23:31 | s1_d1_3b_lora_s2 | 0.548 | 0.495 | 0.631 |
| – | 2026-10-11 23:40 | smoke_clef_lora_gpu (4 frames) |  |  | 0.631 |
| 39 | 2026-10-12 03:59 | s1_clef_flash_lora | 0.552 | 0.553 | 0.631 |
| – | 2026-10-12 05:08 | zs_clef_27b_bfloat16_full_4bit_smoke8 (8 frames) |  |  | 0.631 |
| 40 | 2026-10-12 06:07 | zs_clef_27b_bfloat16_full_4bit | 0.266 | 0.230 | 0.631 |
| – | 2026-10-12 06:10 | zs_jev_27b_vl_bfloat16_full_4bit_smoke8 (8 frames) |  |  | 0.631 |
| 41 | 2026-10-12 08:49 | zs_jev_27b_vl_bfloat16_full_4bit | 0.319 | 0.259 | 0.631 |
| 42 | 2026-10-13 14:17 | famd_eva02_base_anatomy | 0.592 | 0.561 | 0.631 |
| *2026-10-13 15:02: First commit; queue F1 already lists the Clef-Flash vision LoRA (planned after the d1-3B vision LoRA and the language-only Clef-Flash LoRA test results)* | | | | | |
| 43 | 2026-10-13 15:05 | famd_eva02_large_anatomy | 0.611 | 0.600 | 0.631 |
| *2026-10-13 19:13: Augmentation defect fixed (commit 014103d); corrected _aug re-runs queued* | | | | | |
| *2026-10-13 19:50: Endoscapes test-split reading pre-specified (commit e281177) before its tables were opened* | | | | | |
| 44 | 2026-10-13 19:55 | enc_eva02_base_ft_aug | 0.608 | 0.571 | 0.631 |
| 45 | 2026-10-13 21:06 | enc_eva02_large_ft_aug | 0.617 | 0.594 | 0.631 |
| 46 | 2026-10-13 21:12 | enc_surgenet_cholec_ft_aug | 0.480 | 0.482 | 0.631 |
| 47 | 2026-10-13 21:29 | enc_resnet50_ft_aug | 0.401 | 0.361 | 0.631 |
| 48 | 2026-10-13 22:29 | s1_d1_3b_lora_vis_e4 | 0.603 | 0.571 | 0.631 |
| 49 | 2026-10-14 00:25 | s1_d1_3b_lora_vis_aug | 0.600 | 0.590 | 0.631 |
| 50 | 2026-10-14 02:50 | s1_omni_full | 0.198 | 0.190 | 0.631 |
| 51 | 2026-10-14 03:46 | enc_eva02_large_ft_aug_s1 | 0.617 | 0.594 | 0.631 |
| 52 | 2026-10-14 04:00 | enc_eva02_base_ft_aug_s1 | 0.584 | 0.572 | 0.631 |
| 53 | 2026-10-14 04:31 | enc_eva02_large_ft_aug_s2 | 0.610 | 0.589 | 0.631 |
| 54 | 2026-10-14 04:39 | enc_eva02_base_ft_aug_s2 | 0.559 | 0.513 | 0.631 |
| 55 | 2026-10-14 06:35 | s1_d1_3b_lora_vis_aug_s1 | 0.601 | 0.607 | 0.631 |
| 56 | 2026-10-14 08:31 | s1_d1_3b_lora_vis_aug_s2 | 0.599 | 0.602 | 0.631 |
| *2026-10-14 13:46: Machine reboot ends the first Clef-Flash vision LoRA at step 925 (not evaluated on test)* | | | | | |
| *2026-10-15 10:42: Reading rule for the vision-tower control written before its run (commit f4f57f4)* | | | | | |
| 57 | 2026-10-15 12:13 | s1_d1_3b_tower_head | 0.572 | 0.542 | 0.631 |
| 58 | 2026-10-15 15:04 | s1_clef_flash_lora_vis | 0.628 | 0.638 | 0.631 |
| *2026-10-23 12:34: Review queue I: two more Clef-Flash vision LoRA seeds and an augmentation-matched language-only Clef-Flash LoRA* | | | | | |
| 59 | 2026-10-23 16:31 | s1_clef_flash_lora_vis_s1 | 0.595 | 0.629 | 0.638 |
| 60 | 2026-10-23 20:29 | s1_clef_flash_lora_vis_s2 | 0.624 | 0.631 | 0.638 |
| 61 | 2026-10-23 23:48 | s1_clef_flash_lora_aug | 0.572 | 0.560 | 0.638 |

Written, time stamp (local time, 2026) recorded in the run’s prediction metadata. Best before, highest test mAP of any model trained in this study whose test predictions existed before this run; released models (EdgeCVS-5M, PercEVA) are excluded from that column. Validation mAP is the only quantity used to choose among System One variants and checkpoints; test results were nevertheless visible when later configurations were planned, so every SAGES comparison is exploratory. Run names: zs, zero-shot; enc, encoder; s1, System One adaptation; _aug, corrected augmentation; _s1, _s2, seed repeats; temp, temporal heads; famd, anatomy-assisted.
